# Alternative explanations for death in 1.3 million fatal reports to the Food and Drug Administration Adverse Event Reporting System, 2015–2026

**DOI:** 10.64898/2026.12.05.26369738

**Authors:** Maria Antonietta Barbieri, Francesco Paolo Speca, Angela Boccia, Maurizio Sessa

## Abstract

**Background:** Counts of Individual Case Safety Reports (ICSRs) with a fatal outcome in the Food and Drug Administration Adverse Event Reporting System (FAERS) are often read as counts of deaths caused by drugs. How often the reports themselves document another explanation for the death is unknown. This study quantified, across all fatal reports in FAERS, how often the report documents an explanation for the death other than the suspected drug, and described the reports in which it does not.

**Methods:** Descriptive analysis of ICSRs with death recorded as an outcome in the FAERS quarterly files from the first quarter (Q1) of 2015 through Q1 2026, one version per case. Suspected drugs among the 300 most frequently reported active ingredients were mapped to Anatomical Therapeutic Chemical (ATC) level 4 classes. Pre-specified rules applied to structured report fields (MedDRA preferred terms, indications, and drugs in any role) allocated each death to one of seven categories: 1) underlying disease; 2) suicide, overdose or poisoning; 3) alcohol, illicit drug or toxin; 4) competing fatal condition; 5) other drugs with the same risk only; 6) highly complex report; or 7) none documented. The rules were also applied to the 30 most frequent class–event combinations and validated against a blinded reviewer on 300 reports.

**Results:** Of 1,332,500 fatal cases (mean age 62.5 ± 19.7 years; 54.0% of those with known age were ≥65 years), 796,709 (59.8%) documented at least one explanation for the death other than another drug: underlying disease in 42.2% (mostly cancer), suicide, overdose or poisoning in 9.9%, a competing fatal condition in 5.3%, and alcohol, illicit drugs or toxins in 2.4%. Another 1.6% reported only other drugs with the same risk, and 0.6% were highly complex reports. No explanation was documented in 507,054 cases (38.1%): 25.7% of all fatal cases reported no clinical event, most often only the term ‘Death’; 2.5% reported an event that is a recognized risk of a reported drug, such as bleeding during anticoagulation; and 9.9% another clinical event. In the 30 most frequent class–event combinations (84,980 deaths), an explanation was documented in 62.5–100% of deaths per combination (median 96.9%). Agreement between the rules and the reviewer was complete (κ = 1.00).

**Conclusions:** The number of fatal reports in FAERS is not a count of drug-caused deaths. Six in ten fatal reports document an explanation for the death other than the suspected drug, a quarter contain no clinical information, and one in eight describes a clinical event without a documented alternative. Fatal reports are a starting point for case-level assessment, not a measure of drug-attributable mortality.

## 1. Introduction

Medication-related harm remains a major concern for patient safety, particularly in patients with complex clinical conditions and multiple pharmacological treatments (1, 2). Multimorbidity and polypharmacy frequently coexist, especially among older adults, creating challenges for medication management and the interpretation of suspected adverse drug reactions (ADRs) (3, 4). These challenges are particularly relevant when death is reported as an outcome, because the underlying disease, concomitant treatments, and circumstances of exposure may complicate the assessment of the suspected drug’s contribution (5). The Food and Drug Administration Adverse Event Reporting System (FAERS) collects individual case safety reports (ICSRs) concerning adverse events (AEs) and medication errors associated with drugs (5, 6). Although FAERS provides valuable information on suspected drug–event combinations, spontaneous reporting system (SRS) databases are affected by incomplete information, duplicate submissions, reporting biases, and the absence of reliable exposure denominators (5, 7, 8). Consequently, reporting frequencies cannot be interpreted as incidence rates, and the presence of a suspected drug does not establish that it caused the reported event or death (5, 6, 8). Fatal reports are nevertheless often counted as if each were a death caused by the suspected drug. In FAERS, death is recorded as an outcome of the case rather than of a specific event, and a single report can list several suspected drugs, concomitant medications, clinical events, and indications that reflect serious underlying disease. A death reported after drug exposure may be explained by the disease for which the drug was given, by intentional self-poisoning or misuse, or by a condition unrelated to treatment, and reports differ widely in the information they provide for judging whether a case is drug-related (9). Reports involving therapeutic use, overdose, medication errors, misuse, or intentional self-harm also represent different exposure circumstances that require separate consideration (2, 10, 11). Previous studies have investigated fatal outcomes in SRS databases from an administrative perspective (who and when these types of ICSRs were reported) without focusing on the clinical context of the AEs and the presence of alternative causes (12), or have focused on fatal AEs in specific clinical settings (13, 14). Marwitz et al. characterized all FAERS reports with an outcome of death received through 2017 and manually reviewed a random sample for the availability of key information such as the cause of death (12), but how often the structured data of fatal reports point to an explanation for the death other than the suspected drug has not been quantified across the database. Without this information, the number of fatal reports cannot be put in perspective (12, 13). To fill this gap, this study quantified, for every report with a fatal outcome recorded in FAERS from 2015 to the first quarter of 2026, whether the report itself documents an explanation for the death other than the suspected drug, allocated each death to one category of explanation, and described the deaths for which no explanation was documented. The fatal reports were also characterized by demographic and reporting patterns, suspected drugs and pharmacological classes, co-reported clinical events, and circumstances of exposure, and the explanations were examined in detail for the 30 most frequently reported drug class–event combinations.

## 2. Material and Methods

### 2.1 Study Design and Data Source

A descriptive pharmacovigilance study was conducted using ICSRs from FAERS. The analysis included reports with death recorded as an outcome in FAERS quarterly datasets covering January 2015 through March 2026 (first quarter of 2026), submitted from the United States and other countries. ICSRs contained information on patient demographics, suspected and concomitant medications, therapeutic indications, AEs, reporting characteristics, and clinical outcomes. FAERS data are publicly available, and no access approval or restriction applied. The study adhered to the general principles of “REporting of A Disproportionality analysis for drUg Safety signal detection using individual case safety reports in PharmacoVigilance” (READUS-PV) statement (15, 16) where applicable; items specific to disproportionality analysis were marked as not applicable, and the completed checklist is provided in Supplementary Table S1.

### 2.2 Case Identification and Selection Criteria

FAERS quarterly data extract files spanning from the first quarter of 2015 to the first quarter of 2026 were downloaded in zipped ASCII format from the FDA website (https://fis.fda.gov/extensions/FPD-QDE-FAERS/FPD-QDE-FAERS.html; accessed on 24 June 2026). Data underwent cleaning and deduplication before analysis. ICSRs were identified according to the fatal outcome information available in the database, using the outcome code “DE” (death); the reaction term “Death” in the REAC file was not used to define fatal cases. Duplicate reports were handled by retaining, for each CASEID, only the most recent version with a recorded fatal outcome (latest FDA receipt date, then highest PRIMARYID), reducing 1,488,662 records (1,488,602 distinct reports) to 1,332,500 distinct cases.

### 2.3 Variable and Subgroups Definitions

The variables examined included patient age, sex, reporter type, the number of reported medications, and the number of therapeutic indications recorded for each case. Age-specific analyses focused on pediatric patients (≤17 years), adults (18–64 years), and older adults (≥65 years), and, in a separate analysis, on young adults aged 18–29 years; proportions by age group were calculated among cases with known age. For statistical analyses, age was arbitrarily categorized into seven groups: 0–4, 5–11, 12–17, 18–29, 30–49, 50–64, and ≥65 years. Ages were converted to years, and values below 0 or above 120 years (n = 15) were set to missing; missing values were retained and reported as missing, without imputation. Reporter qualification was grouped as physician, pharmacist, other health professional, consumer, or lawyer, and reporter country as United States or other.

Medications designated in FAERS as primary suspect (PS) or secondary suspect (SS) were both included as suspected drugs for analyses of pharmacological classes and individual active ingredients. Concomitant medications (C) were considered when describing the number of reported drugs per case. Both PS and SS drugs were included to capture all drugs regarded by the reporter as potentially involved in the event. The active ingredient was derived from the FAERS active ingredient field, converted to uppercase, with salt forms merged into the base ingredient using a list of common salt suffixes (e.g. hydrochloride, sulfate), while combination products were kept as single entries; less common salts (e.g. oxycodone terephthalate, escitalopram oxalate) and biosimilar suffixes (e.g. etanercept-szzs) were kept as reported and therefore appear as separate entries within their class. Suspected drugs were classified according to the fourth level (chemical/therapeutic/pharmacological subgroup) of the Anatomical Therapeutic Chemical (ATC) classification system, using RxNorm/RxClass for drug-to-class mapping of the 300 most frequently reported suspected active ingredients. Supplementary Table S2 lists these classes (RxClass was queried in November 2026), their members, and the members’ other codes. Because a single ICSR could contain multiple suspected medications, individual cases could be associated with more than one active ingredient or ATC class. Drug-related frequencies were calculated using distinct fatal cases rather than the total number of drug entries. Co-reported AEs, coded as Medical Dictionary for Regulatory Activities (MedDRA) preferred terms (PTs), were examined to characterize the clinical information accompanying reports with fatal outcomes. Circumstances of drug exposure were arbitrarily classified from co-reported PTs into seven categories: 1) suicide or self-harm, 2) medication error, 3) accidental exposure, 4) abuse or misuse, 5) off-label use, 6) unspecified overdose, and 7) no exposure-circumstance term (normal use or circumstances not reported). When PTs of several categories were present, the first category was assigned. ‘Toxicity to various agents’, which in FAERS mostly accompanies overdose of unstated intent, was classified as unspecified overdose, ‘Intentional product use issue’ as off-label use, and ‘Suicidal ideation’ was not used to define suicide or self-harm (Supplementary Table S3). An additional subgroup comprised ICSRs containing exactly one suspected drug (PS or SS) and no more than one recorded therapeutic indication. This definition was used to identify ICSRs with limited documented pharmacological and clinical context and was not interpreted as evidence of monotherapy or absence of comorbidities.

### 2.4 Statistical Analyses

All analyses were descriptive. Categorical variables were summarized as absolute frequencies and percentages, while continuous variables were expressed as means with standard deviations or medians with interquartile ranges, as appropriate. The demographic and reporting characteristics of fatal cases were examined overall and across predefined age groups. Temporal reporting patterns were assessed using annual case counts, with the first quarter of 2026 considered separately because of incomplete annual coverage. Pharmacological patterns were characterized by ranking the most frequently reported suspected active ingredients and ATC classes. The distributions of suspected drugs, co-reported AEs, and circumstances of drug exposure were examined overall and across age groups and by sex. Associations between ATC classes and co-reported clinical events were explored descriptively using case-based percentages and heatmaps. Because individual cases could involve multiple suspected drugs and clinical events, these categories were not mutually exclusive. Alternative explanations for death were assessed for all fatal cases and, in more detail, for the 30 most frequent ATC class–event combinations (Section 2.5). Additional descriptive analyses were performed in predefined subgroups based on the number of suspected drugs and recorded indications and in young adults. Data processing, statistical analyses, and visualizations were performed using Python (version 3.13.18) in Google Colab (pandas 2.2.3, NumPy 2.4.6, SciPy 1.16.3, Matplotlib 3.10.0, Seaborn 0.13.2, and PyArrow 23.0.1).

### 2.5 Alternative Explanations for Death

Each fatal ICSR was assessed with pre-specified rules applied to structured fields only, because report narratives are not public: all MedDRA PTs, all indications, and all drugs in any role (PS, SS, C, or interacting). The rules are regular expressions matched on MedDRA terms and normalized ingredient names, combined with drug lexicons and event families (Supplementary Table S4). When present, an explanation for the death other than the suspected drug was assigned to one of six arbitrarily defined categories: (1) underlying disease or confounding by indication, that is, a disease that can by itself explain the death, reported as an indication or as a PT: malignancy, transplantation or HIV infection, haemophagocytic lymphohistiocytosis, pulmonary hypertension, interstitial lung disease, chronic obstructive pulmonary disease, liver cirrhosis, end-stage renal disease, and, as indications, peptic ulcer disease, heart failure, or a psychiatric disorder when suicide or self-harm was reported; (2) suicide, overdose, or poisoning, in which the drug is the means of death rather than a therapy: PTs of completed or attempted suicide, overdose, poisoning, or toxicity to various agents, or self-harm stated as the indication; (3) alcohol, an illicit drug, or a non-medicinal toxin reported among the drugs, or substance misuse or dependence; (4) a competing fatal condition: sepsis or serious infection, pneumonia, COVID-19, ischaemic heart disease, heart failure, stroke, pulmonary embolism, major haemorrhage, or injury or external cause; (5) co-exposure to drugs of another pharmacological group with a recognized risk for the same event, such as an antiplatelet agent with an anticoagulant for haemorrhage, which is a co-attribution rather than an alternative to a drug; and (6) a highly complex report, defined as ≥20 suspected ingredients, or ≥10 suspected ingredients and ≥20 PTs, for which attribution to one drug was not attempted. These thresholds correspond to the 99.5th percentile of suspected ingredients and approximately the 99th percentile of PTs per case in the study population; 0.6% of all cases met them.

All 1,332,500 fatal cases were assessed at case level, and each death was allocated to a single category by the hierarchy highly complex report, underlying disease, suicide or overdose, alcohol or illicit drug or toxin, competing fatal condition, other drugs with the same risk, and none documented. Because no index drug or event is defined at case level, two adaptations prevented a possible adverse reaction from being counted as its own explanation (Supplementary Table S5). First, a competing condition was not counted when a drug reported in any role carries a recognized risk of that condition: infections with immunosuppressive or myelosuppressive drugs; haemorrhage with antithrombotic agents, non-steroidal anti-inflammatory drugs (NSAIDs), systemic corticosteroids, or selective serotonin or serotonin–noradrenaline reuptake inhibitors (SSRIs/SNRIs); and ischaemic heart disease, heart failure, ischaemic stroke, and pulmonary embolism with a list of drugs with recognized cardiovascular or thrombotic risk. Respiratory failure, organ failure, anaphylaxis, and other acute events that are frequently drug-induced were not counted as competing conditions. Second, category (5) required at least two drugs from different pharmacological groups sharing the risk of the reported event, at least one of them suspected. The main measure was the proportion of deaths with at least one explanation other than another drug (categories 1 to 4). Deaths without a documented explanation were divided into reports with no clinical event (only non-clinical or mode-of-death PTs, such as ‘Death’, ‘Cardiac arrest’, or ‘Drug ineffective’), reports whose clinical event is a recognized risk of a reported drug (the competing conditions not counted above), and reports with another clinical event. Six sensitivity analyses were performed: competing conditions counted regardless of the drugs’ risk; stricter complexity thresholds (≥30 suspected ingredients, or ≥15 suspected ingredients and ≥30 PTs); complexity rule switched off; reports with minimal information (no clinical PT and no informative indication) excluded from the denominator; underlying disease counted only when reported as a PT; and malignancy not counted when reported only as a reaction term, because in some reports the cancer is itself the alleged adverse reaction.

For each of the 30 most frequent ATC class–event combinations (ranked by the number of distinct cases among co-reported clinical events), the same rules were applied with reference to the class and the event: conditions on the pathway of the index event were not counted as competing (e.g. further bleeding for gastrointestinal haemorrhage), category (5) required a drug from a group other than those that define the class, and a drug of the class given for the event itself was counted as confounding by indication (Supplementary Table S4). Five sensitivity analyses were performed: S1, category (5) excluded; S2, category (5) restricted to co-suspected drugs (PS or SS); S3, stricter complexity thresholds; S4, complexity rule switched off, so that the clinical rules were applied to every report; and S5, reports with minimal information (only the index PT and no informative indication) excluded from the denominator. Because the same death could appear in more than one combination, the number of distinct deaths and the proportion counted more than once are also reported. The case-level evidence for every death in the 30 combinations is provided in Supplementary Data S1, with a guide in Supplementary Appendix S1.

The rules were validated on a stratified random sample of 300 ICSRs (10 per combination). A reviewer with pharmacovigilance expertise (AB), blinded to the output of the rules, judged from the full structured report whether it documented an explanation for the death other than the class–event combination (yes, no, or cannot judge). Agreement between the rules and the reviewer was measured with Cohen’s κ, and the sensitivity, specificity, and positive predictive value of the rules against the reviewer were estimated with Wilson 95% confidence intervals (CIs).

## 3. Results

### 3.1 Characteristics and Temporal Distribution of Fatal Reports

A total of 1,332,500 cases reporting death as an outcome were identified in the FAERS quarterly datasets covering the period from the first quarter of 2015 to the first quarter of 2026. Age was known for 841,506 cases (63.2%); among these, 28,357 (3.4%) involved pediatric patients aged ≤17 years, 358,431 (42.6%) adults aged 18–64 years, and 454,712 (54.0%) older adults aged ≥65 years. The mean age was 62.5 ± 19.7 years in the overall population, 7.8 ± 6.2 years in pediatric patients, 48.8 ± 12.3 years in adults aged 18–64 years, and 76.7 ± 7.8 years in older adults. Male patients accounted for 45.9% of all cases, compared with 38.7% involving female patients. A higher proportion of male than female patients was also recorded in the pediatric (48.0% vs. 43.8%), adult (51.6% vs. 46.5%), and older-adult (53.6% vs. 43.8%) ICSRs (Table 1). Age was missing for 490,994 cases (36.8%) and sex was missing or unknown for 204,996 cases (15.4%), mostly among cases with unknown age (37.5% of them) (Table 1).

**Table 1.**
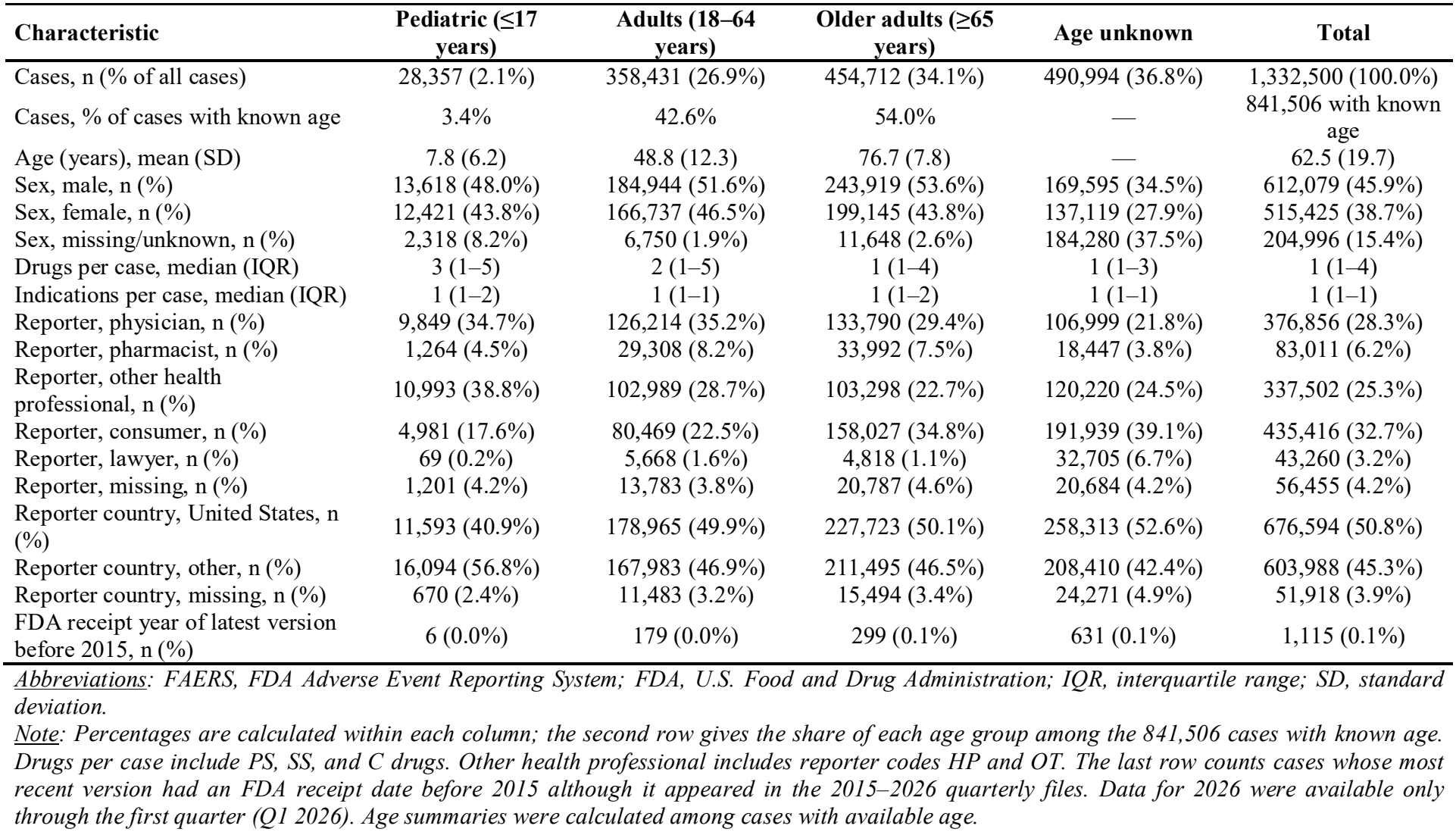
Characteristics of FAERS reports with death recorded as an outcome, stratified by age group, 2015–2026.

The median number of reported medications per case was 1 (Q1–Q3 1–4) in the overall population, 3 (1–5) among pediatric patients, 2 (1–5) among adults aged 18–64 years, and 1 (1–4) among older adults. Parent–child reports (prenatal or breast-milk exposure terms) accounted for 3.0% of pediatric cases and did not explain the higher number of drugs (median 3, Q1–Q3 1–5, after their exclusion). The median number of recorded therapeutic indications was 1 in all groups. Consumers were the most frequent reporters overall (32.7%) and among older adults (34.8%), whereas health professionals submitted most pediatric reports (physicians 34.7%, pharmacists 4.5%, other health professionals 38.8%). Lawyers submitted 3.2% of all reports and 6.7% of those with unknown age, and 50.8% of reports originated from the United States (Table 1). By year of first FDA receipt, the annual number of cases rose from 110,147 in 2015 to peaks in 2018 (137,599) and 2020 (142,602) and then declined to 99,220 in 2025 (Figure 1a). The 2018 peak coincided with 20,567 lawyer-submitted reports (15.0% of that year, versus at most 6.2% in other years), 84.6% of which listed three or more opioids as suspects; the 2020–2021 increase coincided with a rise in consumer reports, from 38,942 in 2019 to 49,254 in 2020 (Figure 1b).

**Figure 1.**
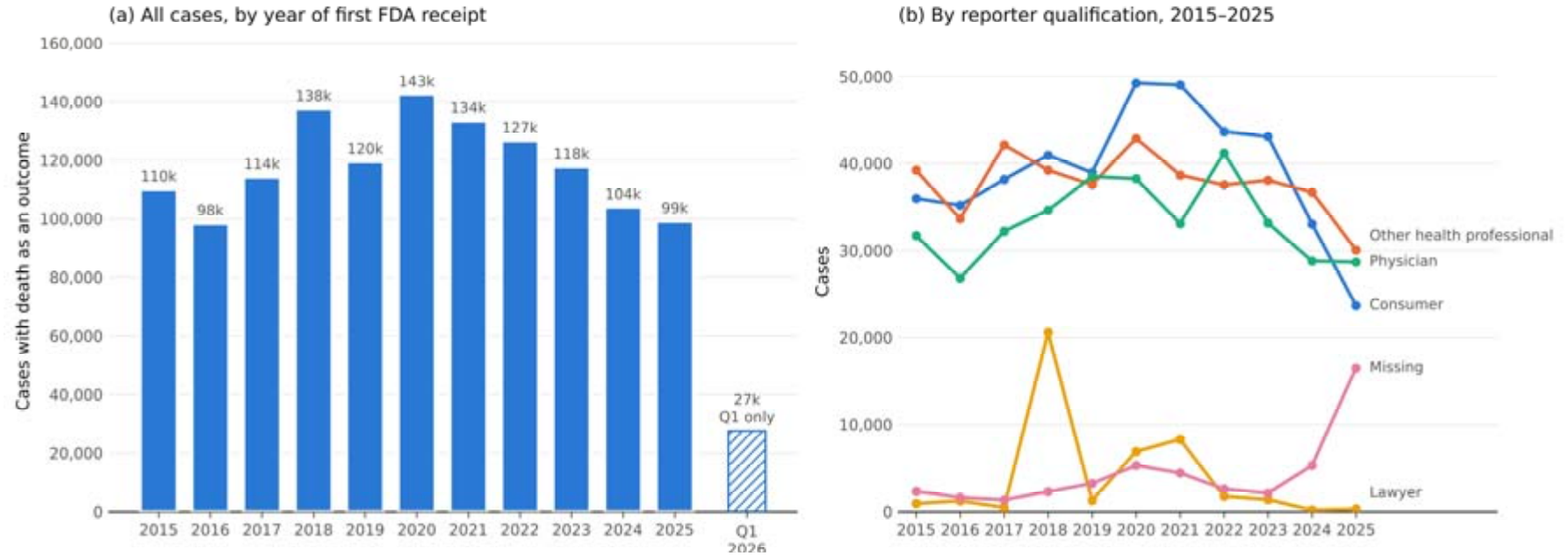
Cases with death recorded as an outcome in FAERS by year of first FDA receipt, 2015–Q1 2026. *Legend: (a) All cases; the hatched bar shows the first quarter of 2026 only and is not comparable with full years. (b) Cases by reporter qualification, 2015–2025 (other health professional includes pharmacists and reporter codes HP and OT). The year of first receipt is the earliest FDA receipt date among the versions of a case in the study files; 1,116 cases first received before 2015 are included in the total but not shown.*

### 3.2 Distribution of Suspected Drugs and Pharmacological Classes

The distribution of suspected drugs and co-reported events across ATC classes is shown in Figure 2. Natural opium alkaloids were the most frequently reported class, appearing in 75,781 distinct cases with death recorded as an outcome, followed by other immunosuppressants (62,787), anilides (62,402), programmed cell death protein 1/programmed death-ligand 1 (PD-1/PD-L1) inhibitors (55,567), and direct factor Xa inhibitors (47,500). Oxycodone was the leading reported active ingredient among natural opium alkaloids (55,122 cases), while lenalidomide predominated among other immunosuppressants (35,369 cases). Acetaminophen/hydrocodone combination was the most frequently reported entry among anilides (31,901 cases), and nivolumab was the leading entry among PD-1/PD-L1 inhibitors (23,907 cases). Among direct factor Xa inhibitors, apixaban (28,453 cases) and rivaroxaban (19,239 cases) were particularly prominent. Other frequently reported entries included adalimumab among tumor necrosis factor-alpha inhibitors, dexamethasone among systemic corticosteroids (ATC: A01AC), fentanyl (the only ingredient mapped to ATC N01AH, opioid anesthetics), and alprazolam among benzodiazepine derivatives. Overall, oxycodone was the most frequently reported suspected drug, followed by fentanyl (43,469), morphine (37,445), lenalidomide, acetaminophen/hydrocodone, acetaminophen/oxycodone (31,529), acetaminophen (31,111), rituximab (29,605), and hydromorphone (28,476).

**Figure 2.**
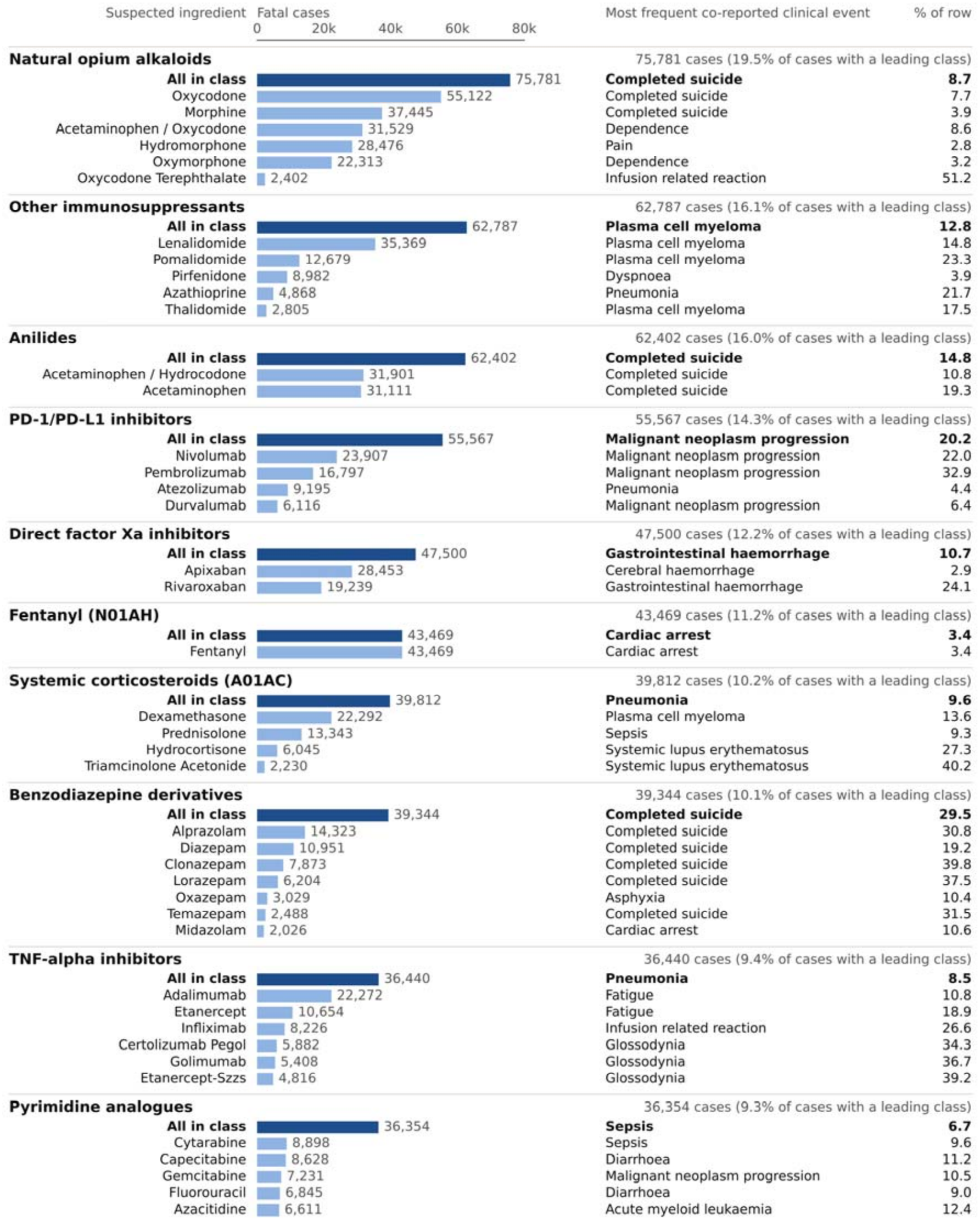
Suspected active ingredients and most frequent co-reported clinical event in the ten leading ATC classes of FAERS reports with death recorded as an outcome. *Legend: For each of the ten ATC level 4 classes with the most distinct fatal cases, the first row gives the class and the following rows its suspected active ingredients with at least 2,000 cases (up to ten), ranked by the number of distinct cases. Bars show the number of distinct fatal cases on a common scale; the right-hand columns give the most frequently co-reported clinical event (MedDRA PT) and its percentage of the cases in that row. Suspected drugs were those designated PS or SS; drug-to-class mapping (level 4) used RxNorm/RxClass for the 300 most frequently reported suspected active ingredients, and each ingredient was assigned to a single class. Non-clinical or contextual terms (e.g. death, off-label use, overdose terms, drug ineffective) were excluded from the clinical events. Class percentages are shares of the 388,933 cases with at least one of the ten classes. Class names followed by an ATC code are descriptive labels (Supplementary Table S2). PD-1/PD-L1, programmed cell death protein 1/death ligand 1; TNF, tumor necrosis factor*.

Among older adults (≥65 years), no exposure-circumstance term was recorded in most cases across the ten leading ATC classes (86–98%), while off-label use reached 11.7% among systemic corticosteroids (A01AC) (Supplementary Figure S1). In pediatric patients (≤17 years), off-label use was more frequent (13.0% of all pediatric cases versus 4.5% of older-adult cases), particularly among tacrolimus and ruxolitinib (ATC: D11AH; 30.0%), methylprednisolone (D07AA; 28.8%), and calcineurin inhibitors (27.9%) (Supplementary Figure S2).

### 3.3 Alternative Explanations for Death in All Fatal Reports

Of the 1,332,500 fatal cases, 796,709 (59.8%) documented at least one explanation for the death other than another drug (Figure 3a). By the hierarchy, 561,924 deaths (42.2%) were allocated to underlying disease, 132,039 (9.9%) to suicide, overdose, or poisoning, 31,598 (2.4%) to alcohol, an illicit drug, or a toxin, and 71,148 (5.3%) to a competing fatal condition. A further 20,729 deaths (1.6%) reported only other drugs with the same risk, and 8,008 (0.6%) were highly complex reports. No explanation was documented for 507,054 deaths (38.1%). Because the categories overlapped, each was reported more often than its allocated share: underlying disease in 42.4% of all deaths, suicide or overdose and competing conditions in 10.6% each, other drugs with the same risk in 7.9%, and alcohol, illicit drugs, or toxins in 5.6%. The categories are described below one at a time; their distribution across the 30 most frequently reported ATC classes is given in Supplementary Table S6.

**Figure 3.**
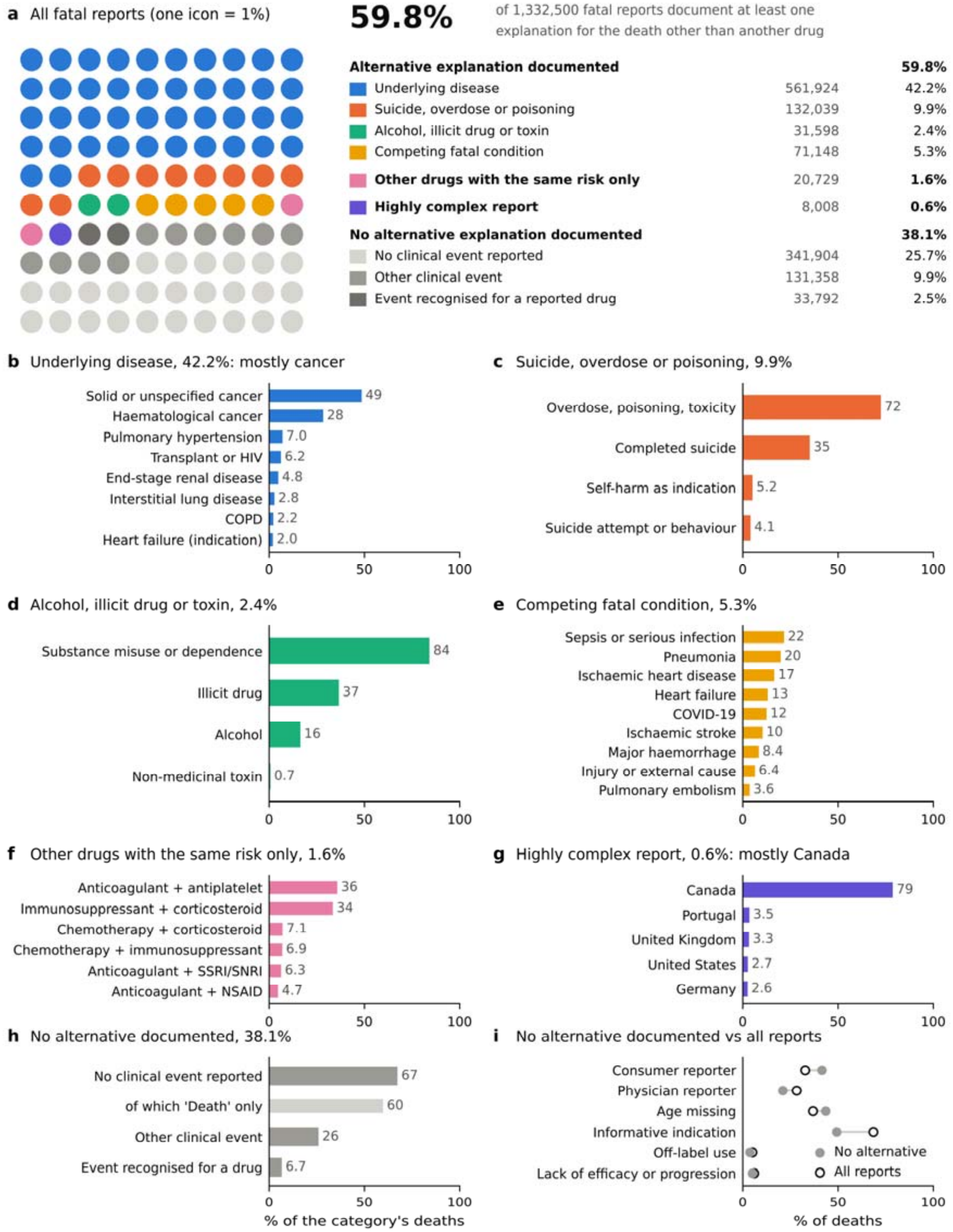
Alternative explanations for death in all 1,332,500 fatal reports in FAERS, 2015–Q1 2026. *Legend: (a) Each death was allocated to one category by the hierarchy highly complex report, underlying disease, suicide, overdose or poisoning, alcohol or illicit drug or toxin, competing fatal condition, other drugs with the same risk, and none documented; each icon represents 1% of the deaths (shares rounded to 100 icons by the largest remainder). Deaths with no documented explanation are divided into reports with no clinical event (only non-clinical or mode-of-death terms), reports whose clinical event is a recognized risk of a reported drug, and reports with another clinical event. (b–g) Specific explanations among the deaths allocated to each category, as percentages of that category’s deaths (not mutually exclusive); in (f), the most frequent pairs of pharmacological groups; in (g), the reporter country. (h) Subgroups of the deaths without a documented explanation; the light bar is the share whose only PT was ‘Death’. (i) Characteristics of the deaths without a documented explanation compared with all fatal reports. Explanations were derived from structured report fields only (MedDRA PTs, indications, drugs in any role) with pre-specified rules (Section 2.5; Supplementary Tables S4 and S5); a competing condition was not counted when a reported drug carries the same recognized risk. FAERS 2015– Q1 2026, one version per CASEID*.

#### Underlying disease

Cancer accounted for most of this category: a solid or unspecified malignancy was reported in 48.6% and a haematological malignancy in 28.4% of the 561,924 deaths, followed by pulmonary hypertension (7.0%), transplantation or HIV infection (6.2%), end-stage renal disease (4.8%), interstitial lung disease (2.8%), chronic obstructive pulmonary disease (2.2%), and heart failure as an indication (2.0%) (Figure 3b). In 67.0% of these deaths the disease was documented only as an indication. Underlying disease was the allocated category for 87–93% of the deaths involving platinum compounds, pyrimidine analogues, nitrogen mustard analogues, and PD-1/PD-L1 inhibitors, and for 76–84% of those involving other immunosuppressants and antihypertensives for pulmonary arterial hypertension (Supplementary Table S6). In 70,895 deaths of this category, a malignancy was reported only as a reaction term; 24,992 of them involved ranitidine, withdrawn from the US market in 2020 because of N-nitrosodimethylamine contamination (17), and 46.0% of these ranitidine reports were submitted by lawyers, so the cancer there is the alleged reaction rather than an independent explanation.

#### Suicide, overdose, or poisoning

Among the 132,039 deaths of this category, overdose, poisoning, or toxicity to various agents was reported in 72.5%, completed suicide in 35.2%, self-harm stated as the indication in 5.2%, and a suicide attempt or suicidal behaviour in 4.1% (Figure 3c). Of the 50,072 reports of completed suicide, 46,438 were allocated here; of the remainder, 3,586 were allocated to underlying disease, mostly a psychiatric disorder (3,038), and 48 were highly complex reports. This category accounted for 59–68% of the deaths involving natural opium alkaloids, other opioids, oripavine derivatives, hydrocodone and codeine (R05DA), anilides, SSRIs, other antidepressants, and benzodiazepine derivatives (Supplementary Table S6).

#### Alcohol, illicit drug, or toxin

Substance misuse or dependence was reported in 84.2% of the 31,598 deaths of this category, an illicit drug in 36.6%, alcohol in 16.4%, and a non-medicinal toxin in 0.7% (Figure 3d). The category was most frequent among deaths involving fentanyl (N01AH; 25.6%), benzodiazepine derivatives (16.1%), and natural opium alkaloids (13.6%).

#### Competing fatal condition

Among the 71,148 deaths with a competing condition not accompanied by a reported drug with the same recognized risk, sepsis or serious infection was reported in 21.7%, pneumonia in 19.9%, ischaemic heart disease in 16.6%, heart failure in 13.2%, COVID-19 in 12.5%, ischaemic stroke in 10.4%, major haemorrhage in 8.4%, injury or an external cause in 6.4%, and pulmonary embolism in 3.6% (Figure 3e). Counting competing conditions regardless of the risk of the reported drugs raised the proportion of deaths with an explanation other than another drug from 59.8% to 63.4%.

#### Other drugs with the same risk only

In 20,729 deaths, the only documented explanation was co-exposure to drugs of different pharmacological groups sharing the risk of the reported event, most often an anticoagulant with an antiplatelet agent (35.8%) or an immunosuppressant with a systemic corticosteroid (33.5%), followed by chemotherapy with a corticosteroid (7.1%) or an immunosuppressant (6.9%) and an anticoagulant with an SSRI/SNRI (6.3%) or an NSAID (4.7%) (Figure 3f). This category was most frequent among deaths involving aspirin (A01AD; 17.7%) and direct factor Xa inhibitors (13.2%).

#### Highly complex reports

The 8,008 highly complex reports listed a median of 43 suspected products and 30 PTs; 78.8% came from Canada (Figure 3g), and they were concentrated among antirheumatic and immunosuppressive treatments, accounting for 19.6% of the deaths involving folic acid analogues, 18.1% of those involving prednisone and budesonide/formoterol (A07EA), 15.8% of those involving TNF-alpha inhibitors, and 15.6% of those involving CD20 inhibitors.

#### No explanation documented

Two-thirds (67.4%) of the 507,054 deaths without a documented explanation reported no clinical event, and in 88.8% of these the only PT was ‘Death’ (Figure 3h). Compared with all fatal reports, these reports were more often submitted by consumers (46.7% vs. 32.7%) and from the United States (62.9% vs. 50.8%), and age was more often missing (48.3% vs. 36.8%). Their leading suspected drugs were treatments for chronic diseases, such as apixaban (5.3%), denosumab (4.1%), darbepoetin alfa (2.7%), adalimumab (2.6%), aflibercept (2.2%), clozapine (2.2%), pimavanserin (2.0%), and sacubitril/valsartan (2.0%), and the leading informative indications were Parkinson’s disease, rheumatoid arthritis, multiple sclerosis, neovascular age-related macular degeneration, and osteoporosis. A further 33,792 deaths (6.7% of the group) reported a clinical event that is a recognized risk of a reported drug: bleeding with antithrombotic or related drugs (37.0%), infection with immunosuppressive drugs (38.0%), or a cardiovascular event with a drug of cardiovascular risk (26.8%); rivaroxaban (14.8%), rosiglitazone (8.9%), apixaban (4.3%), and dabigatran (4.2%) were the leading suspects. The remaining 131,358 deaths (25.9%) reported another clinical event, most often disease progression, renal failure, dyspnoea, acute kidney injury, falls, respiratory failure, or multiple organ dysfunction syndrome; pimavanserin (3.4%), carbidopa/levodopa (3.0%), and clozapine (2.2%) were the leading suspects, and Parkinson’s disease was the leading indication. Overall, deaths without a documented explanation less often had an informative indication (49.3% vs. 68.5% of all fatal reports) and were rarely associated with off-label use (3.7% vs. 5.1%) (Figure 3i). Taken together, 165,150 deaths (12.4% of all fatal reports) described a clinical event without a documented explanation other than the drugs.

## 3.4 Sensitivity analyses

The proportion of deaths with an explanation other than another drug was 59.9% with stricter complexity thresholds, 60.1% with the complexity rule switched off, 63.4% when competing conditions were counted regardless of the drugs’ risk, and 70.8% when the 221,625 reports with minimal information were excluded. It decreased to 55.8% when malignancies reported only as reaction terms were not counted and to 35.2% when underlying disease was counted only when reported as a PT (Supplementary Table S6).

## 3.5 Co-reported Clinical Events Across Pharmacological Classes, Age Groups, and Sex

Completed suicide was the most frequently recorded PT (50,072 cases), followed by pneumonia (42,603), cardiac arrest (30,875), sepsis (28,993), and malignant neoplasm progression (28,973). Among ICSRs reporting completed suicide, the most frequently involved ATC classes were benzodiazepine derivatives (11,587 cases), anilides (9,262), SSRIs (9,249), and other antidepressants (8,225); within classes, completed suicide was reported in 40% of cases involving other antidepressants, 36% of those involving SSRIs, and 29% of those involving benzodiazepine derivatives. Among reports involving PD-1/PD-L1 inhibitors, malignant neoplasm progression was recorded in 20% of cases. Dyspnoea accounted for 12% of reports involving platelet aggregation inhibitors excluding heparin (B01AC, a class that includes the prostacyclin analogues treprostinil, selexipag, and epoprostenol), whereas gastrointestinal haemorrhage was reported in 11% of cases involving direct factor Xa inhibitors (Supplementary Figure S3).

In older adults, malignant neoplasm progression was reported in 22% of cases involving PD-1/PD-L1 inhibitors, plasma cell myeloma in 13% of those involving other immunosuppressants, and gastrointestinal haemorrhage in 12% of cases involving direct factor Xa inhibitors. Other notable findings included dyspnoea in 11% of ICSRs involving antihypertensives for pulmonary arterial hypertension and diarrhoea in 12% of those involving other protein kinase inhibitors (Supplementary Figure S4). In pediatric patients, multiple organ dysfunction syndrome was reported in 21% of cases involving tacrolimus and ruxolitinib (D11AH) and in 13% of cases involving systemic corticosteroids (A01AC). Bacterial infection was reported in 14% of cases involving methylprednisolone (D07AA) (Supplementary Figure S5).

Sex-stratified analyses revealed differences in the magnitude of some class–event associations (Supplementary Figure S6). Completed suicide was reported in 40% of female and 21% of male cases involving benzodiazepine derivatives, 25% and 19% of those involving anilides, and 16% and 10% of those involving natural opium alkaloids. Malignant neoplasm progression was recorded in 24% of female and 21% of male cases involving PD-1/PD-L1 inhibitors, and plasma cell myeloma in 14% and 12% of cases involving other immunosuppressants. Cases with missing or unknown sex were not included in this analysis. Sex was missing in 49.4% of cases involving fentanyl (N01AH), 36.5% of those involving anilides, and 34.1% of those involving natural opium alkaloids, compared with 15.4% overall, so these comparisons exclude a large share of the opioid and analgesic reports.

## 3.6 Alternative Explanations in the 30 Most Frequent Class–Event Combinations

The assessment of the 30 most frequent class–event combinations covered 84,980 distinct deaths; 32.3% of these deaths appeared in more than one combination. At least one alternative or contributing explanation was documented in 62.5% to 100% of deaths per combination (median 96.9%); without the category ‘other drug with the same risk’, the range was 15.3% to 100% (median 89.9%) (Figures 4–6; Supplementary Figure S7; Supplementary Table S7).

**Figure 4.**
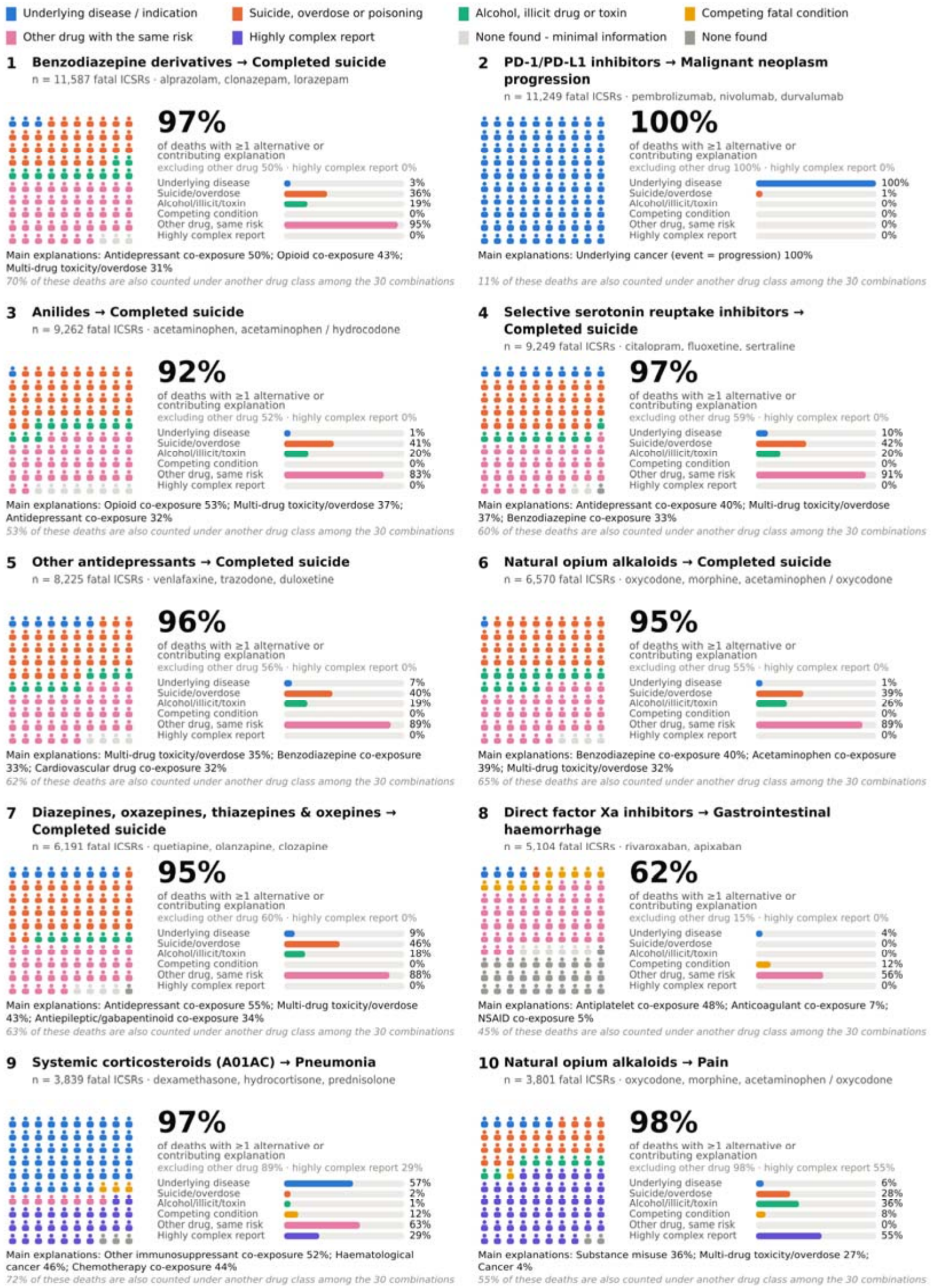
Alternative explanations for death in the 30 most frequent ATC class–event combinations (combinations 1– 10). *Legend: Each icon represents 1% of the fatal ICSRs of the combination and is coloured by the first applicable explanation (order: highly complex report, underlying disease, suicide or overdose, alcohol or illicit drug or toxin, competing fatal condition, other drug with the same risk). Bars show the percentage of ICSRs with each explanation (not mutually exclusive). The large number is the percentage with at least one alternative or contributing explanation; below it, the percentage without the category ‘other drug with the same risk’ (sensitivity analysis S1) and the percentage of highly complex reports (*≥*20 suspected ingredients, or* ≥*10 suspected ingredients and* ≥*20 PTs). Main explanations are the three most frequent specific explanations; the last line gives the share of the deaths also counted under another class among the 30 combinations. Explanations were derived from structured ICSR fields only (MedDRA PTs, indications, drugs in any role) with pre-specified rules (Section 2.5; Supplementary Tables S4 and S7; Supplementary Data S1). Class names followed by an ATC code are descriptive labels (Supplementary Table S2). A compact summary of the 30 combinations is given in Supplementary Figure S7. FAERS 2015–Q1 2026, one version per CASEID*.

**Figure 5.**
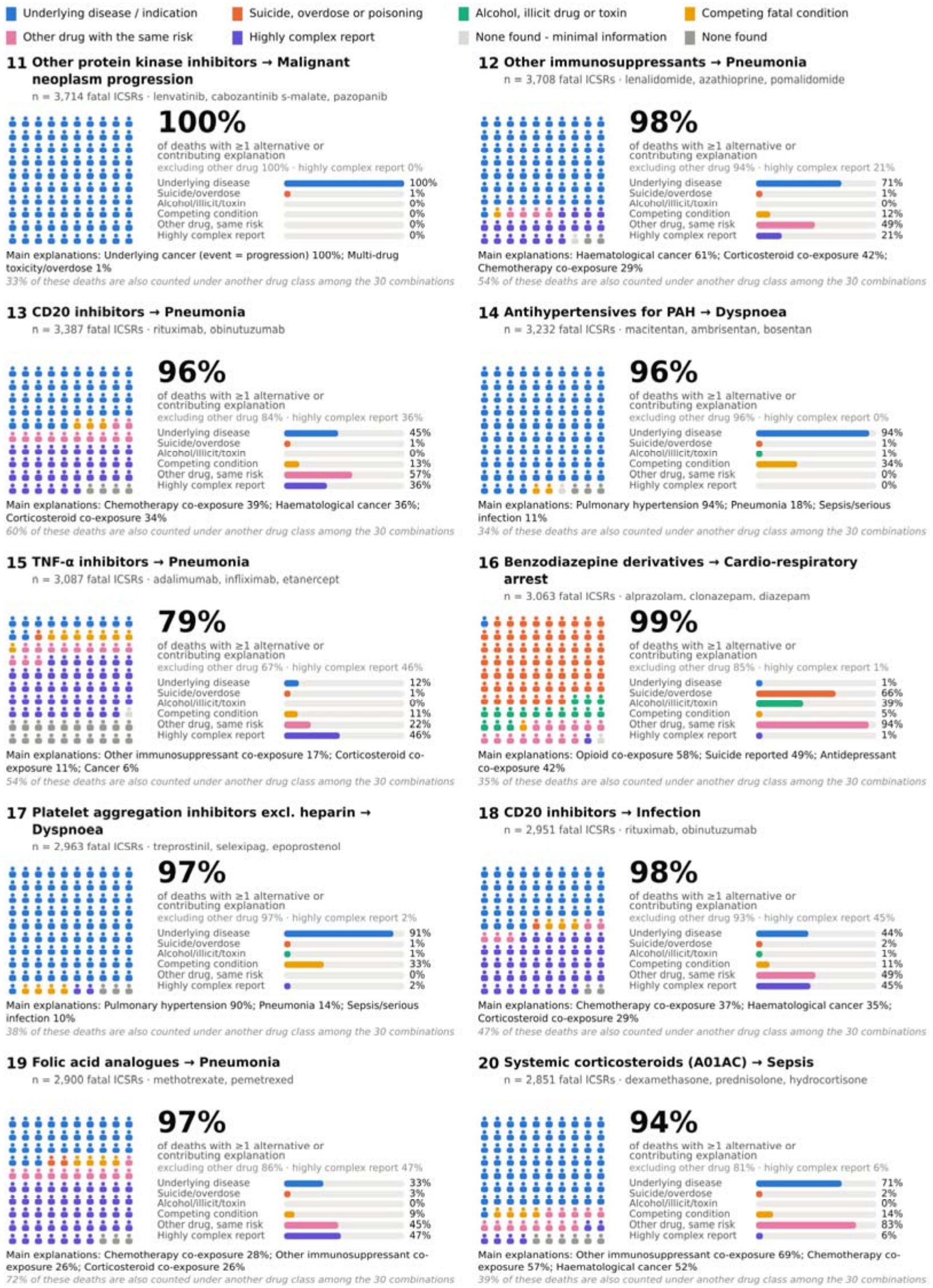
Alternative explanations for death in the 30 most frequent ATC class–event combinations (combinations 11– 20). *Legend: Each icon represents 1% of the fatal ICSRs of the combination and is coloured by the first applicable explanation (order: highly complex report, underlying disease, suicide or overdose, alcohol or illicit drug or toxin, competing fatal condition, other drug with the same risk). Bars show the percentage of ICSRs with each explanation (not mutually exclusive). The large number is the percentage with at least one alternative or contributing explanation; below it, the percentage without the category ‘other drug with the same risk’ (sensitivity analysis S1) and the percentage of highly complex reports (*≥*20 suspected ingredients, or* ≥*10 suspected ingredients and* ≥*20 PTs). Main explanations are the three most frequent specific explanations; the last line gives the share of the deaths also counted under another class among the 30 combinations. Explanations were derived from structured ICSR fields only (MedDRA PTs, indications, drugs in any role) with pre-specified rules (Section 2.5; Supplementary Tables S4 and S7; Supplementary Data S1). Class names followed by an ATC code are descriptive labels (Supplementary Table S2). A compact summary of the 30 combinations is given in Supplementary Figure S7. FAERS 2015–Q1 2026, one version per CASEID*.

**Figure 6.**
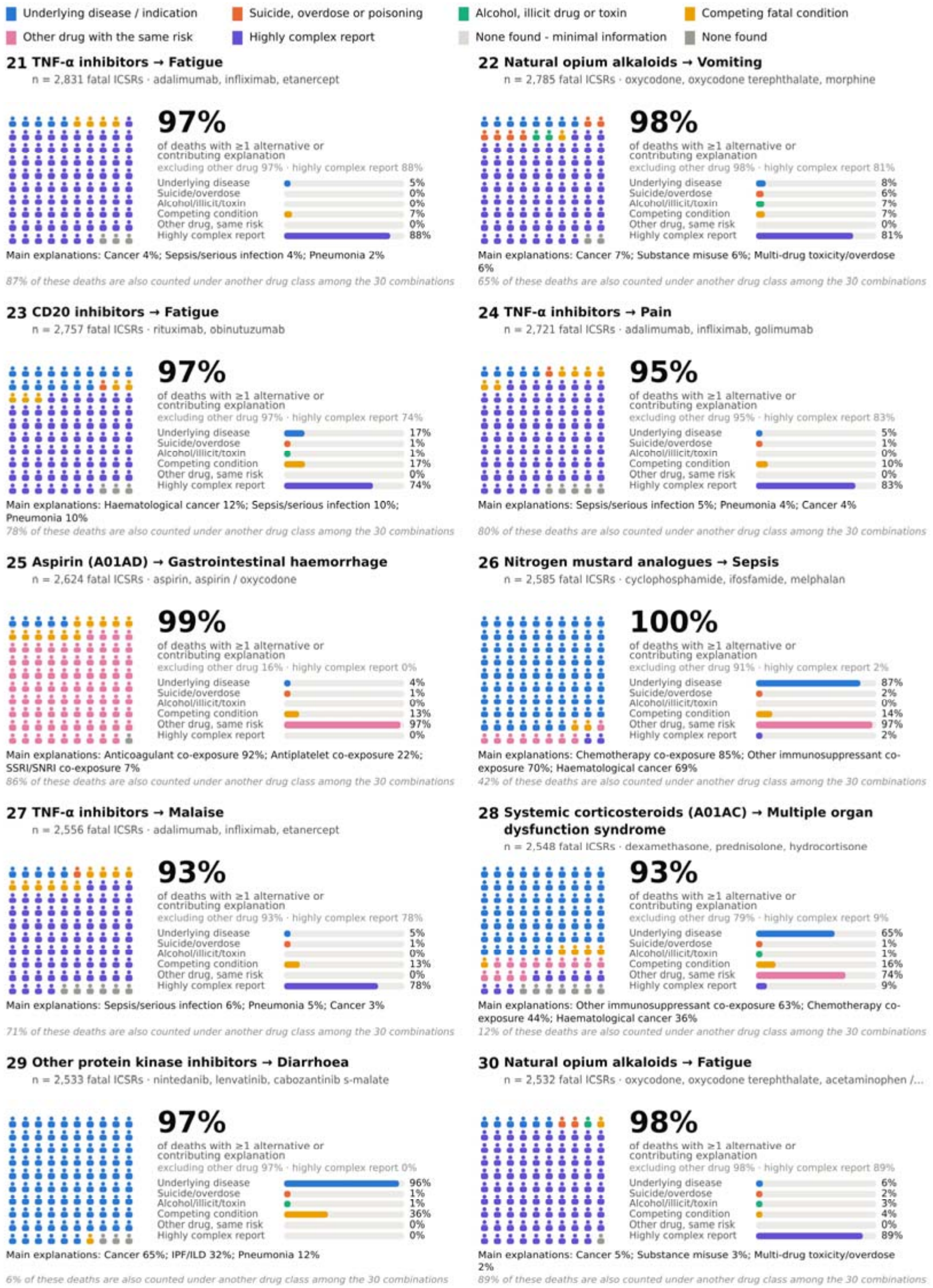
Alternative explanations for death in the 30 most frequent ATC class–event combinations (combinations 21– 30). *Legend: Each icon represents 1% of the fatal ICSRs of the combination and is coloured by the first applicable explanation (order: highly complex report, underlying disease, suicide or overdose, alcohol or illicit drug or toxin, competing fatal condition, other drug with the same risk). Bars show the percentage of ICSRs with each explanation (not mutually exclusive). The large number is the percentage with at least one alternative or contributing explanation; below it, the percentage without the category ‘other drug with the same risk’ (sensitivity analysis S1) and the percentage of highly complex reports (≥20 suspected ingredients, or ≥10 suspected ingredients and ≥20 PTs). Main explanations are the three most frequent specific explanations; the last line gives the share of the deaths also counted under another class among the 30 combinations. Explanations were derived from structured ICSR fields only (MedDRA PTs, indications, drugs in any role) with pre-specified rules (Section 2.5; Supplementary Tables S4 and S7; Supplementary Data S1). Class names followed by an ATC code are descriptive labels (Supplementary Table S2). A compact summary of the 30 combinations is given in Supplementary Figure S7. FAERS 2015–Q1 2026, one version per CASEID.*

In the suicide-related combinations, at least one explanation was documented in 95.8% of deaths involving other antidepressants (venlafaxine, trazodone, duloxetine, and mirtazapine), 96.8% of those involving SSRIs, and 97.3% of those involving benzodiazepine derivatives. Co-exposure to another drug with a similar risk was the most frequent category (88.7%, 91.3%, and 94.7%, respectively), followed by suicide or overdose terms (40.2%, 41.8%, and 35.8%). For other antidepressants, the most frequent co-exposures were benzodiazepines (33.0%), cardiovascular drugs (31.9%), and antiepileptics or gabapentinoids (31.3%); for benzodiazepine derivatives, antidepressants (50.2%) and opioids (42.9%). Without the ‘other drug’ category, the proportions were 55.8%, 58.9%, and 49.8%.

For PD-1/PD-L1 inhibitors and other protein kinase inhibitors with malignant neoplasm progression, the underlying malignancy was identified in 100% of reports, which follows from the definition because the index event is itself disease progression. Among direct factor Xa inhibitor reports with gastrointestinal haemorrhage, 91% involved rivaroxaban; at least one explanation was documented in 62.5%, mainly co-exposure to antiplatelet agents (47.9%), other anticoagulants (7.3%), and NSAIDs (5.4%), and in 15.3% without the ‘other drug’ category. For aspirin (A01AD) with gastrointestinal haemorrhage, the corresponding proportions were 99.1% and 15.9%; 92.3% of these reports also listed an anticoagulant, and 86.4% of the deaths were also counted under another class.

For dyspnoea, pulmonary hypertension was reported in 93.6% of cases involving antihypertensives for pulmonary arterial hypertension (PAH) and in 89.7% of those involving platelet aggregation inhibitors, a combination dominated by prostacyclin analogues (treprostinil 44%, selexipag 23%, epoprostenol 22%; clopidogrel 7%); in the latter, pneumonia (14.4%) and sepsis (10.2%) were also recorded as competing fatal conditions. Highly complex reports accounted for 74–89% of reports in six combinations of TNF-alpha inhibitors, CD20 inhibitors, or natural opium alkaloids with fatigue, pain, malaise, or vomiting. In the sensitivity analyses, restricting co-exposure to co-suspected drugs (S2) and stricter complexity thresholds (S3) lowered the proportions by at most 6.3 and 1.7 percentage points, switching off the complexity rule (S4) by at most 9.9 points, and excluding minimal-information reports (S5) raised them by at most 8.1 points (Supplementary Table S7).

In the validation sample of 300 reports, the rules identified an explanation in 285 and none in 15, and the reviewer agreed in all 300 (agreement 100%; κ = 1.00). The sensitivity of the rules against the reviewer was 100% (95% CI 98.7–100), the specificity 100% (95% CI 79.6–100), and the positive predictive value 100% (95% CI 98.7–100).

## 3.7 Selected Case Subgroups

A separate analysis restricted to cases with exactly one suspected drug (PS or SS) and no more than one recorded therapeutic indication showed a different distribution of individual drugs and co-reported clinical events (Supplementary Figure S8). Apixaban was the most frequently reported suspected drug, followed by lenalidomide and denosumab. The most frequently reported clinical events included pneumonia, cardiac arrest, and malignant neoplasm progression.

An additional age-specific analysis focused on young adults aged 18–29 years. Benzodiazepine derivatives (5,476 cases), fentanyl (N01AH; 4,571), and natural opium alkaloids (4,169) were the most frequently reported ATC classes in this age group. Completed suicide was the leading co-reported event, followed by cardiac arrest and cardiorespiratory arrest (Supplementary Figure S9). Exposure circumstances varied across classes: abuse or misuse terms were recorded in 71.2% of cases involving fentanyl (N01AH), 56.6% of those involving cocaine (N01BC), and 53.0% of those involving drugs used in opioid dependence, and suicide or self-harm terms in 46.4% of SSRI cases, 42.1% of cases involving diazepine, oxazepine, thiazepine, and oxepine antipsychotics, and 41.4% of other-antidepressant cases; accidental exposure accounted for less than 1% of cases in every class (Supplementary Figure S10).

## 4. Discussion

In this analysis of 1,332,500 fatal reports submitted to FAERS between 2015 and the first quarter of 2026, six in ten reports documented an explanation for the death other than the suspected drug, and a quarter contained no clinical information at all. Only 12.4% of the fatal reports described a clinical event without a documented explanation other than the drugs, and even these do not establish that a drug caused the death. The number of fatal reports therefore describes how often a death was reported in temporal association with a drug, not how many deaths drugs caused, and quoting it as drug-attributable mortality overstates what the reports document (5, 6, 12). Three reporting contexts accounted for most of the deaths with an explanation: deaths during treatment of advanced or life-threatening disease, mostly cancer; deaths in which the drug was the means of suicide or overdose, or was taken with alcohol or illicit drugs; and deaths in which a competing fatal condition was reported. These patterns were unevenly distributed across drug classes and age groups, reinforcing that fatal reports should be interpreted within the clinical context in which they arise (5, 12).

### 4.1 What the Categories of Explanation Show

Underlying disease was the largest category, and cancer accounted for three-quarters of it. Patients receive antineoplastic and immunosuppressive drugs because they have a disease that is often fatal, so their death is frequently determined by that disease, a typical instance of confounding by indication. This aligns with the FDA’s position that the presence of a drug in a fatal report does not establish causation and that underlying disease, concomitant treatments, and circumstances of exposure must be weighed in individual case assessment (5, 6). An underlying disease does not exclude a drug contribution: infections and organ toxicity are recognized effects of several antineoplastic and immunosuppressive drugs, and hyperprogression was first described in patients treated with anti-PD-1/PD-L1 agents (18) and has also been examined in FAERS (19). The category also depends on what reporters record. In two-thirds of these deaths the disease was documented only as an indication, and in ranitidine reports, nearly half of them submitted by lawyers after the 2020 market withdrawal (17), the cancer is the alleged reaction; counting underlying disease only when it was reported as a PT, or ignoring malignancies reported only as reactions, lowered the overall proportion to 35.2% and 55.8%, respectively, and these values bound the main estimate from below.

Suicide, overdose, and poisoning formed the second category and dominated the reports involving opioids, acetaminophen, antidepressants, and benzodiazepines. In these reports, the drug is usually the means of death rather than a therapy whose adverse effect caused it, and deliberate self-poisoning is reported to FAERS with recognizable patterns of drugs, toxidromes, and multiple drug intake (11). Reports involving therapeutic use, overdose, misuse, abuse, medication errors, and intentional self-harm represent distinct exposure circumstances that require separate consideration and interpretation (2, 10). Together with the deaths involving alcohol, illicit drugs, or substance misuse, these reports describe deaths that occurred outside therapeutic use, and the concentration of benzodiazepine derivatives, fentanyl (N01AH), and natural opium alkaloids among young adults aged 18 to 29 years, whose leading co-reported event was completed suicide, suggests that a substantial fraction of fatal reports in younger populations relates to intentional ingestion rather than to adverse reactions at therapeutic doses. These findings do not quantify risk, because FAERS lacks exposure denominators, but they identify populations and exposure circumstances where targeted prevention, such as counseling on safe storage and access restriction, may be more actionable than signal detection alone (20).

Competing fatal conditions were counted conservatively at case level, because a condition was not counted when any reported drug carries a recognized risk of it; counting all competing conditions raised the overall proportion by 3.6 percentage points. Co-exposure to drugs with the same risk, mostly anticoagulants with antiplatelet agents and immunosuppressants with corticosteroids, is a co-attribution rather than an alternative to a drug: it makes attribution to a single drug less certain but does not exclude a contribution of each drug, and it was therefore excluded from the main measure. Highly complex reports were few and concentrated in reports from Canada listing dozens of antirheumatic and immunosuppressive drugs, a pattern that may reflect repeated or literature-derived submissions not merged by CASEID (8, 21).

### 4.2 Deaths Without a Documented Explanation

Most deaths without a documented explanation carried no clinical information: a quarter of all fatal reports listed no clinical event, usually only the term ‘Death’, and were more often submitted by consumers, from the United States, and without the patient’s age. Their leading suspects were long-term treatments of chronic diseases in older patients, such as anticoagulants, antiresorptive, antianaemic, antirheumatic, and ophthalmic biologics, and drugs for Parkinson’s disease and heart failure, a profile consistent with deaths reported during long-term treatment, in which the occurrence of death rather than an adverse reaction prompted the report. In such reports, neither the drug nor an alternative can be assessed, which is consistent with the frequent absence of key information reported by Marwitz et al. (12); the public FAERS files contain no cause-of-death field, so whether reporters record a cause of death cannot be checked. Reports differ in the information they provide for case identification, and reports without clinical content carry little weight in causality assessment (9).

The deaths in which the report itself is most consistent with a drug contribution were few: 2.5% of all fatal reports described an event that is a recognized risk of a reported drug, such as haemorrhage during treatment with rivaroxaban, apixaban, or dabigatran, infection during immunosuppression, or a cardiovascular event with rosiglitazone, and a further 9.9% described another clinical event without an explanation captured by the rules. Many of the latter involved patients with Parkinson’s disease treated with pimavanserin or levodopa, a progressive neurodegenerative disease that was not among the conditions captured by the rules, so even this group contains deaths explained by the underlying disease. The subgroup restricted to one suspected drug and at most one recorded indication, dominated by apixaban, lenalidomide, and denosumab with pneumonia, cardiac arrest, and malignant neoplasm progression among the leading events, illustrates how even apparently simplified fatal cases retain substantial clinical complexity and should not be read as evidence of monotherapy or absence of comorbidities.

### 4.3 Class–Event Combinations

The 30 most frequent class–event combinations showed the same picture in more detail. Completed suicide was reported in 40% of cases involving other antidepressants, 36% of those involving SSRIs, and 29% of those involving benzodiazepine derivatives, and suicide or self-harm terms were recorded in 42% of the other-antidepressant reports, in line with previous FAERS analyses (22). Antidepressants and benzodiazepines are prescribed for disorders whose core symptoms include suicidal ideation and behaviour, so the reported fatal events may largely reflect the treated condition; spontaneous reports cannot separate this from a drug effect, and antidepressants carry a boxed warning for suicidality in children, adolescents, and young adults (23). A recent systematic review found that prescribed benzodiazepine use is associated with a significantly elevated risk of suicide (24), but observational designs cannot disentangle the contribution of the underlying psychiatric condition from that of the exposure. Concomitant exposure to other drugs with a similar risk profile was identified in 89% of other-antidepressant reports and in 95% of benzodiazepine reports (with antidepressants co-exposed in 50% and opioids in 43%), reflecting the frequent co-prescription of benzodiazepines with antidepressants for overlapping indications (25); both are individually associated with suicidal behaviour (24), and the combination of opioids with benzodiazepines carries a boxed warning for serious risks and death (26). At the same time, these findings do not exclude a possible drug contribution: benzodiazepines can cause paradoxical disinhibition and impair impulse control, some antidepressants lower the seizure threshold and are cardiotoxic in overdose, and their combination increases toxicity in overdose (27). Without the ‘other drug’ category, 50–60% of the suicide-related deaths still had a documented alternative explanation, mainly suicide or overdose terms and alcohol or illicit drugs, which we regard as the more conservative estimate (Figures 4–6). Because the death outcome in FAERS applies to the case rather than to a specific event, a class–event combination does not show that the event caused the death, and the same death can appear under several classes (32.3% of the deaths in this analysis).

For direct factor Xa inhibitors, gastrointestinal haemorrhage was co-reported in 11% of cases, and alternative explanations were identified in 62% of reports, mainly concomitant antiplatelet agents (48%), other anticoagulants (7%), and NSAIDs (5%). Reports of rivaroxaban with gastrointestinal haemorrhage (n = 4,642) were mostly submitted by consumers (79%) and clustered between 2015 and 2020 (1,576 in 2020 alone, fewer than 120 per year afterwards), a pattern suggestive of stimulated reporting; this may explain why 91% of the factor Xa inhibitor reports in this combination involved rivaroxaban, although apixaban was the more frequently reported factor Xa inhibitor overall. Concomitant antiplatelet use is a recognized risk factor for gastrointestinal bleeding in patients on direct oral anticoagulants, and pharmacodynamic interactions with NSAIDs and antiplatelet agents increase the risk of haemorrhage among users of these drugs (28, 29). The lower proportion in this combination (62% versus 96–97% in the psychotropic combinations) partly reflects the rules themselves, because the suicide, overdose, and alcohol or illicit drug categories apply to psychotropic deaths but not to bleeding, and the difference persists without the ‘other drug’ category (15% versus 50–60%), which is consistent with a direct and pharmacologically plausible link between anticoagulants and haemorrhage. For dyspnoea with PAH-targeted antihypertensive drugs and with platelet aggregation inhibitors (in this combination mainly prostacyclin analogues used for PAH, which the ATC system classifies in B01AC), pulmonary hypertension was reported in 94% and 90% of cases, respectively, which most likely reflects confounding by indication, because dyspnoea is a cardinal symptom of pulmonary arterial hypertension and pulmonary hypertension itself is strongly associated with mortality (30).

### 4.4 Age and Temporal Patterns

Older adults accounted for 54.0% of fatal cases with known age, and the overwhelming predominance of reports without an exposure-circumstance term (86–98% across leading classes) suggests that most deaths occurred during treatment of multimorbid patients, where attribution challenges arise from comorbidity and co-medication rather than misuse, although this category also includes reports in which the circumstances of exposure were not described (3, 4, 31). In contrast, pediatric reports showed a more heterogeneous and, in some classes, concerning exposure profile, including off-label use (up to 30% among tacrolimus and ruxolitinib (D11AH) and 29% among methylprednisolone (D07AA)) and infection-related events in reports involving systemic corticosteroids; the identification and interpretation of adverse events in pediatric patients presents well-recognized methodological challenges (20, 32). These age-specific differences suggest that interpretive frameworks and follow-up priorities for fatal reports should be stratified by age rather than applied uniformly.

The observed trajectory, with peaks in 2018 and 2020 and a decline after 2021, more likely reflects changes in who reported than changes in drug-attributable mortality: the 2018 peak coincided with a burst of lawyer-submitted reports listing several opioids, and the 2020–2021 increase with more consumer reports (Figure 1b). Changes in reporting behavior during the COVID-19 pandemic, including pandemic-related surges and distortions in adverse event reporting to FAERS, are well documented (33, 34), and database deduplication practices and administrative processing may also contribute to year-to-year variation (7, 8, 21). Reports without a recorded reporter qualification also increased in 2025. Any temporal interpretation of fatal report counts should therefore be made with caution.

### 4.5 Strengths and Limitations

The strengths of this work include the assessment of every fatal report in FAERS over more than eleven years, pre-specified and openly available rules validated against a blinded reviewer, sensitivity analyses that bound the main estimate, and the joint characterization of suspected drugs, co-reported events, exposure circumstances, and age strata within a single dataset. However, several limitations must be acknowledged. First, spontaneous reporting data suffer from underreporting, reporting bias, incomplete and unverified information, duplicate submissions, and the absence of reliable exposure denominators, so reporting frequencies cannot be interpreted as incidence rates and no causal inference is possible (5–8). Second, the assessment relied on structured fields, because narratives are not public; it identifies documented explanations, not causality, and an explanation does not exclude a drug contribution, just as its absence does not establish one. Third, the allocation to one category depends on the hierarchy, and the case-level adaptations, including the list of drugs with recognized risks, were defined for this study; the rules were validated on reports from the 30 combinations, not on a random sample of all fatal reports. Fourth, underlying disease was frequently documented only as an indication, and malignancy reported as a reaction can be the alleged reaction, as in the ranitidine reports; the sensitivity analyses quantify the effect of both. Fifth, individual cases may contain multiple suspected drugs and events, and class-level percentages describe co-reporting rather than independent risks (35); the death outcome refers to the case and not to a specific event, and 32.3% of the deaths in the combination analysis were counted in more than one combination. Sixth, information on dose, indication, and causality assessment is incomplete and heterogeneous across reports, and dose was not analysed because the FAERS dose field records the prescribed dose rather than the amount taken. Seventh, ATC classes were assigned only to the 300 most frequent suspected ingredients (79.8% of cases had a mapped class), with a simple rule for ingredients with several codes; the 25 classes whose ATC name did not describe their content were relabelled, but class-level results depend on this choice. In addition, age was missing in 36.8% of cases and sex in 15.4% (49.4% in fentanyl cases), which limits the age- and sex-stratified analyses; 2026 data cover only the first quarter; litigation-related or solicited reports could not be identified individually; and FAERS reports reflect US and non-US reporting to the FDA, so generalizability to other pharmacovigilance systems is limited.

## 5. Conclusions

Fatal reports in FAERS are a signal that a death occurred during or after drug exposure, not a count of deaths caused by drugs. Six in ten document an explanation for the death other than the suspected drug, mostly the disease being treated or the intentional or non-therapeutic use of the drug, a quarter carry no clinical information, and only one in eight describes a clinical event without a documented alternative. Totals of fatal reports, by drug or overall, should therefore not be presented as drug-attributable mortality: the deaths for which the report describes a clinical event during treatment without a competing explanation are a minority of the total. Rather than supporting causal claims for any drug or class, the categories proposed here can be used to triage fatal cases in pharmacovigilance workflows, to direct follow-up to the reports in which a drug contribution is most plausible, and to plan pharmacoepidemiologic studies with defined populations and exposure denominators where needed. Recording the cause of death and the clinical course in fatal reports would make this assessment possible for the quarter of reports that currently contain no clinical information.

## Ethics approval

This study used publicly available, de-identified data from the FDA Adverse Event Reporting System; ethics approval and informed consent were not required.

## Data and code availability

FAERS data are publicly available from the FDA website (https://fis.fda.gov/extensions/FPD-QDE-FAERS/FPD-QDE-FAERS.html). The analysis code (Python notebooks that reproduce all tables and figures of the manuscript and the Supplementary Material), the ATC mapping table, and the complete rule set for the assessment of alternative explanations are available at https://github.com/mauriziosessaku/fatal_cases_FAERS. No study protocol was registered.

## Data Availability

All data produced are available online at https://github.com/mauriziosessaku/fatal_cases_FAERS

