## Supplementary appendix for "Alternative explanations for death in 1.3 million fatal reports to the Food and Drug Administration Adverse Event Reporting System, 2015–2026"

### **Supplementary Appendix S1. Structure and use of Supplementary Data S1**

This appendix describes the content and organization of Supplementary Data S1 (Supplementary_Data_S1_alternative_explanations.xlsx), which documents the assessment of alternative or contributing explanations for death described in Section 2.5 of the main text. For each worksheet, the unit of observation, the variables and an illustrative example are reported. All values refer to the published version of the file (rule set version 1.0).

#### **S1.1 Content and scope**

Supplementary Data S1 contains the complete rule set, the results for each of the 30 most frequent ATC class–clinical event combinations, and the classification of each individual case safety report (ICSR) together with the terms that triggered each category. These data allow every percentage reported in Figures 4–6, Supplementary Figure S7 and Supplementary Tables S4 and S7 to be traced to individual reports.

The analysis covers FAERS reports with death recorded as an outcome received between the first quarter of 2015 and the first quarter of 2026, deduplicated by CASEID. The 30 combinations include 84,980 distinct deaths, corresponding to 133,405 case–combination records, because a single death may belong to more than one combination. The workbook was generated by the analysis code available at https://github.com/mauriziosessaku/fatal_cases_FAERS (notebook 02_alternative_explanations); running the code on the same input reproduces the file.

A documented alternative or contributing explanation indicates that the report records another plausible cause of, or contributor to, the death. It does not constitute a causality assessment and does not exclude a contribution of the drug class under study. Only structured fields were used, because case narratives are not available in the public FAERS files.

#### **S1.2 Definitions**

A combination is defined by an ATC level-4 class of a suspected drug (primary or secondary suspect) and an index event, i.e. one MedDRA Preferred Term (PT). Combinations are numbered 1–30 in decreasing order of distinct cases. The unit of analysis is one ICSR within one combination. Index events that share the same clinical logic are grouped into eight event families, which determine the categories assessed for each combination (Section S1.4). Some variable names in the workbook differ from the terminology of the article (Table A1).

**Table A1. Correspondence between workbook terms and the terminology of the article.**

| **Workbook** | **Article** |
| --- | --- |
| pair; rank | combination; combination number (1–30) |
| not_attributable; pct_not_attributable | at least one alternative or contributing explanation |
| any_alternative; pct_clinical_alternative | at least one clinical explanation (categories 1–5) |
| mega; non-attributable report | highly complex report |

Six categories of explanation were defined (Table A2). Categories are not mutually exclusive. Each record is also assigned a primary category, defined as the first category present in the following order: highly complex report, categories 1 to 5, none identified with minimal information, none identified. Primary categories are mutually exclusive and determine the color of the icons in Figures 4–6, whereas the bars in the same figures report the presence of each category irrespective of the order. Categories 1–5 are not assessed in highly complex reports.

**Table A2. Categories of alternative or contributing explanation.**

| **Code** | **Category** | **Fields searched** | **Example of recorded evidence** |
| --- | --- | --- | --- |
| cat1 | Underlying disease or indication | PT, indication | IND: DEPRESSION; PT: METASTASES TO LIVER |
| cat2 | Suicide, overdose or poisoning | PT, indication | PT: INTENTIONAL OVERDOSE |
| cat3 | Alcohol, illicit drug or toxic substance | drug, PT, indication | DRUG[SS]: ALCOHOL |
| cat4 | Competing fatal condition | PT | PT: NECROTISING FASCIITIS |
| cat5 | Other drug with the same risk | drug (any role) | DRUG[C]: ASPIRIN -> Antiplatelet |
| mega | Highly complex report | number of suspected ingredients and PTs | ≥20 suspected ingredients, or ≥10 suspected ingredients and ≥20 PTs |
| none_min | None identified, minimal information | – | index PT only (and non-clinical terms), no informative indication |
| none | None identified | – | – |

Evidence is recorded as PT: *term* for adverse event terms, IND: *term* for indications and DRUG[*role*]: *ingredient* -> *group* for drugs, where the role is PS (primary suspect), SS (secondary suspect), C (concomitant) or I (interacting) and the group is defined in the worksheet Drug lexicons.

**Table A3. Summary measures reported for each combination.**

| **Measure** | **Definition** | **Variable (worksheet Summary)** |
| --- | --- | --- |
| At least one alternative or contributing explanation | any of categories 1–5 or highly complex report | pct_not_attributable |
| At least one clinical explanation | any of categories 1–5 | pct_clinical_alternative |
| Without the category “other drug with the same risk” (S1) | any of categories 1–4 or highly complex report | pct_not_attributable_without_otherdrug |

**Table A4. Sensitivity analyses.**

| **Analysis** | **Modification of the main analysis** |
| --- | --- |
| S1 | Category 5 not counted |
| S2 | Category 5 restricted to co-suspected drugs (PS, SS) |
| S3 | Highly complex report defined as ≥30 suspected ingredients, or ≥15 suspected ingredients and ≥30 PTs |
| S4 | Highly complex report rule not applied; categories 1–5 assessed in all reports |
| S5 | Reports with minimal information excluded from the denominator |

#### **S1.3 Organization of the workbook**

Supplementary Data S1 consists of 15 worksheets (Table A5). Worksheets 1–4 define the rule set, worksheets 5 and 10 contain quality-control checks, worksheets 6–9 and 11–14 report results by combination, and worksheet 15 contains the case-level classification from which all results are derived (Figure A1).

**Table A5. Worksheets of Supplementary Data S1.**

| **No.** | **Worksheet** | **Unit of observation (rows)** | **Content** |
| --- | --- | --- | --- |
| 1 | README | setting of the analysis (7) | rule-set version and fingerprint, parameters, order of categories |
| 2 | Rules | detection rule (38) | terms that define categories 1–4 |
| 3 | Drug lexicons | drug group (50) | active ingredients that define category 5 |
| 4 | Event families | family of index events (8) | categories assessed for each type of index event |
| 5 | Tests | control test (115) | rule controls and synthetic test cases |
| 6 | Summary | combination (30) | all summary measures |
| 7 | Specific explanations | explanation within a combination (661) | frequency of each specific explanation |
| 8 | Sensitivity | combination (30) | results of sensitivity analyses S1–S5 |
| 9 | Table S (manuscript) | combination (30) | Supplementary Table S7 as printed |
| 10 | Independent check | recomputed percentage (5) | comparison with an independent calculation |
| 11 | Complex-report cluster | characteristic (9) | description of highly complex reports |
| 12 | Shared deaths | combination (30) | deaths included in more than one combination |
| 13 | Shared deaths matrix | combination × combination (30 × 30) | overlap between pairs of combinations |
| 14 | In-class drugs | combination (30) | active ingredients of the class in each combination |
| 15 | Cases + evidence | ICSR within a combination (133,405) | category flags, primary category and evidence for each record |

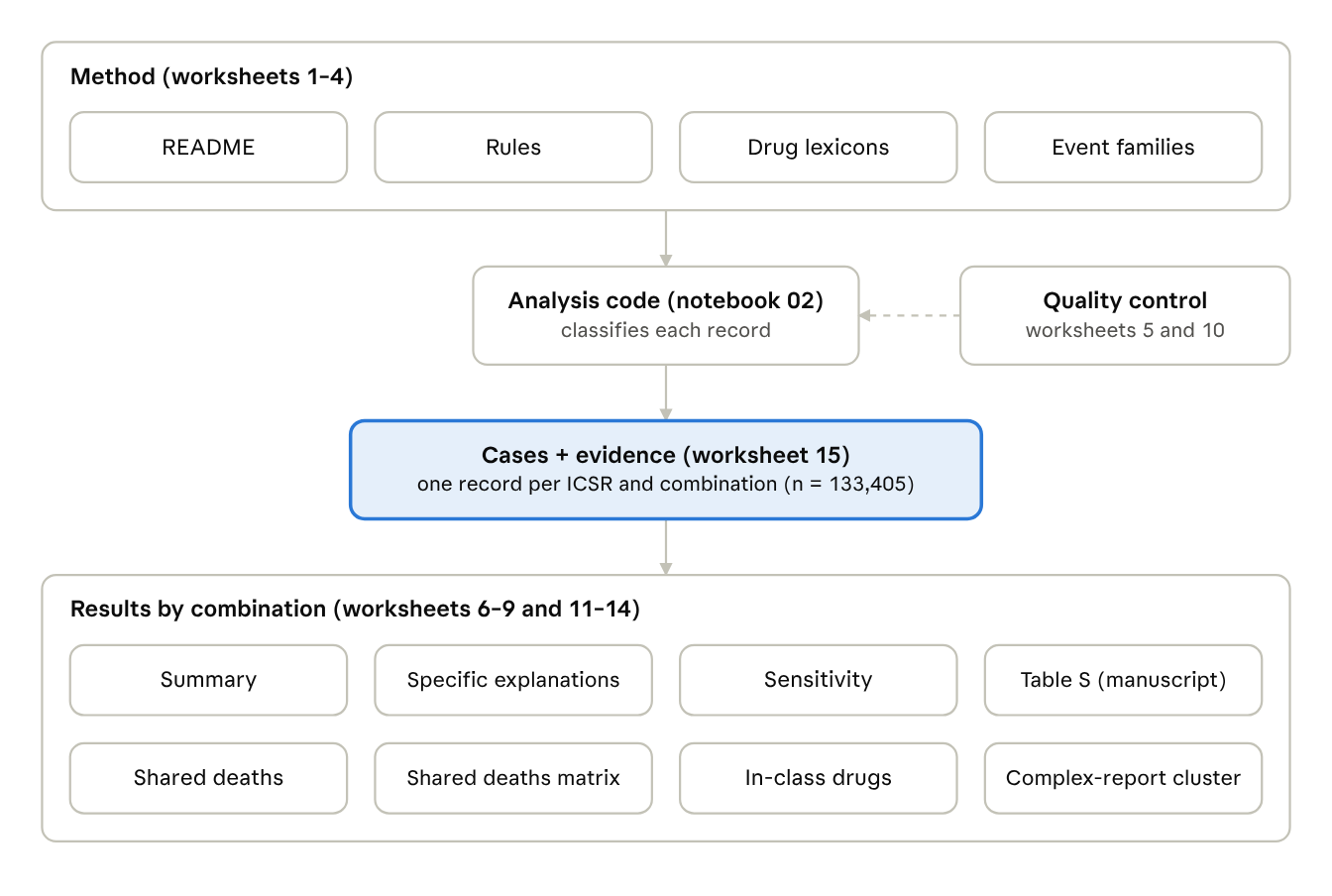

**Figure A1. Structure of Supplementary Data S1.**

*Legend: Worksheets 1–4 define the rule set; the analysis code applies the rules to each record and produces worksheet 15, from which the results by combination (worksheets 6–9 and 11–14) are derived. Worksheets 5 and 10 contain the quality-control checks of the analysis code (dashed arrow).*

#### **S1.4 Worksheets describing the method**

##### **S1.4.1 README**

The worksheet README identifies the analysis that generated the file (Table A6). Two copies of Supplementary Data S1 with the same rule-set fingerprint and parameters were produced with identical rules.

**Table A6. Content of the worksheet README.**

| **Item** | **Description** | **Value** |
| --- | --- | --- |
| Rule set version | version of the rule set | 1.0 |
| Rule set SHA-256 | fingerprint of the rules, drug lexicons, event families, complexity thresholds and order of categories | 7a709f75…a68a4e6 |
| Run (UTC) | date and time of execution | – |
| Parameters | thresholds of the analysis | mega_alone_suspects = 20; mega_min_suspects = 10; mega_min_pts = 20; validation_n_per_pair = 10; validation_seed = 20261118 |
| Hierarchy (icon colour) | order defining the primary category | mega > cat1 > cat2 > cat3 > cat4 > cat5 > none_min > none |
| Unit of analysis | definition of one record | one fatal ICSR within one class–event combination |
| Evidence columns | content of the evidence variables | exact PT, indication or drug (role) that triggered the category |

The parameters mega_alone_suspects, mega_min_suspects and mega_min_pts define a highly complex report (≥20 suspected ingredients, or ≥10 suspected ingredients and ≥20 PTs). The parameters validation_n_per_pair and validation_seed define the validation sample (10 ICSRs per combination, fixed random seed).

##### **S1.4.2 Rules**

The worksheet Rules contains the 38 text rules that define categories 1–4 and two auxiliary definitions; each row is one rule (Table A7). Category 5 is defined through the worksheets Drug lexicons and Event families.

**Table A7. Variables of the worksheet Rules.**

| **Variable** | **Description** |
| --- | --- |
| id | Rule identifier. The prefix indicates the category: X auxiliary, U underlying disease (cat1), S suicide or overdose (cat2), A alcohol, illicit drug or toxic substance (cat3), C competing condition (cat4) |
| category | cat1–cat4 or helper |
| field | Field searched: PT (adverse event terms), INDI (indications), PT\|INDI (either), DRUG (drug names, any role), INDI_OF_CLASS_DRUG (indication of the drug of the class under study) |
| include | Terms that trigger the rule, expressed as a regular expression on upper-case text (\| separates alternatives; ^ and $ denote the start and end of the term) |
| exclude | Terms that prevent a match |
| label | Name of the explanation reported in the figures and in the worksheet Specific explanations |
| rationale | Clinical rationale of the rule |
| families | Event families in which the rule is applied |

Three rules illustrate the logic. C01_SEPSIS searches PTs and includes, among others, SEPSIS, ENDOCARDITIS and NECROTISING FASCIITIS; it is applied to cardio-respiratory arrest, gastrointestinal hemorrhage, dyspnea and non-specific symptoms, but not to infections, for which sepsis lies on the pathway of the index event. U13_PSYCHIATRIC_INDICATION searches indications only, for completed suicide; DEPRESSION is included, whereas RESPIRATORY DEPRESSION is excluded. Psychiatric PTs are not used because they may represent the adverse reaction under study. U14_EVENT_IS_INDICATION_INFECTION identifies reports in which the drug of the class was prescribed for the index event itself, e.g. a systemic corticosteroid prescribed for pneumonia (confounding by indication). The auxiliary rules X01_UNINFORMATIVE_INDICATION and X02_NONCLINICAL_PT define indications without clinical content (e.g. UNKNOWN INDICATION, OFF LABEL USE) and non-clinical PTs (e.g. DEATH, CARDIAC ARREST), which are used only to identify reports with minimal information.

##### **S1.4.3 Drug lexicons**

The worksheet Drug lexicons defines the drugs considered for category 5; each row is one drug group (Table A8). The 50 groups are organized in three lexicons: CNS (20 groups, used for completed suicide and cardio-respiratory arrest), BLEED (10 groups, used for gastrointestinal hemorrhage) and IMMUNO (20 groups, used for infections and multiple organ dysfunction).

**Table A8. Variables of the worksheet Drug lexicons.**

| **Variable** | **Description** |
| --- | --- |
| lexicon | CNS, BLEED or IMMUNO |
| group | Code of the drug group, corresponding to an ATC class (e.g. ANTIPLT, FXA, SSRI) |
| display | Name of the group reported in the evidence and figures (e.g. Antiplatelet) |
| stems | Active ingredients belonging to the group |

A drug contributes to category 5 only when it belongs to a group other than that of the class under study, and regardless of its role (PS, SS, C or I), except in sensitivity analysis S2. Components of fixed-dose combinations are considered separately. For example, in combination 8 (direct factor Xa inhibitors and gastrointestinal hemorrhage), concomitant aspirin matches the group ASPIRIN (display Antiplatelet) and is recorded as DRUG[C]: ASPIRIN -> Antiplatelet; warfarin (group VKA, display Anticoagulant) also contributes, whereas rivaroxaban, which belongs to the group of the class (FXA), does not.

##### **S1.4.4 Event families**

The worksheet Event families specifies the categories assessed for each type of index event (Table A9). Categories 2 and 3 are assessed in all families; categories 1, 4 and 5 depend on the family. The worksheet reports, for each family, the index events, the components of category 1, the rules of category 4, the drug lexicon of category 5, the rule for drugs prescribed for the index event and a note on the clinical rationale.

**Table A9. Event families and categories assessed.**

| **Family** | **Index events** | **Category 1 (underlying disease)** | **Category 4 (competing conditions)** | **Category 5 (lexicon)** |
| --- | --- | --- | --- | --- |
| SUICIDE | completed suicide | psychiatric indication | not assessed | CNS |
| ARREST | cardio-respiratory arrest | malignancy, heart failure, COPD, cirrhosis, end-stage renal disease | all except respiratory failure and organ failure | CNS |
| MNP | malignant neoplasm progression | malignancy (index event) | not assessed | not assessed |
| GI_BLEED | gastrointestinal hemorrhage | malignancy, cirrhosis or varices, end-stage renal disease, peptic ulcer | sepsis, pneumonia, COVID-19, heart failure, stroke, pulmonary embolism, injury | BLEED |
| INFECTION | pneumonia, infection, sepsis | malignancy, transplant or HIV, HLH, COPD, ILD, cirrhosis, end-stage renal disease, drug prescribed for the infection | ischemic heart disease, heart failure, stroke, pulmonary embolism, major hemorrhage, injury, other acute event | IMMUNO |
| MODS | multiple organ dysfunction syndrome | as INFECTION; drug prescribed for the critical illness | as INFECTION | IMMUNO |
| DYSPNOEA | dyspnea | pulmonary hypertension, ILD, COPD, malignancy, heart failure, drug prescribed for dyspnea | all except heart failure and respiratory failure | not assessed |
| SYMPTOM | pain, fatigue, malaise, vomiting, diarrhea | malignancy, ILD, pulmonary hypertension, COPD, cirrhosis, end-stage renal disease, transplant or HIV | all | not assessed |

COPD, chronic obstructive pulmonary disease; HLH, hemophagocytic lymphohistiocytosis; ILD, interstitial lung disease.

For malignant neoplasm progression, every report has category 1 by definition, because the index event is the underlying disease. For dyspnea and non-specific symptoms, category 5 is not assessed; a value of 0% for this category therefore reflects the definition and not the absence of co-medication.

##### **S1.4.5 Tests**

The worksheet Tests reports the controls run before the analysis: 102 rule controls and 13 synthetic cases, all passed (Table A10). The analysis is not executed if any control fails. Ten additional controls of the drug lexicons are reported in the output of the analysis code.

**Table A10. Variables of the worksheet Tests.**

| **Variable** | **Rule control** | **Synthetic case** |
| --- | --- | --- |
| kind | rule control | synthetic case |
| rule | rule tested | – |
| term | term submitted to the rule | – |
| test | – | description of a constructed report |
| expected | TRUE (match required) or FALSE (no match required) | expected primary category |
| observed | result returned | primary category returned |
| pass | TRUE if observed equals expected | TRUE if observed equals expected |
| evidence | – | categories identified and their evidence |

Rule controls test both inclusion and exclusion. For example, U01_MALIGNANCY must match MALIGNANT NEOPLASM PROGRESSION and METASTASES TO LIVER and must not match NEUROLEPTIC MALIGNANT SYNDROME, MALIGNANT HYPERTENSION or BASAL CELL CARCINOMA. Synthetic cases test the complete classification on constructed reports with a known result (Table A11).

**Table A11. Examples of synthetic test cases.**

| **Constructed report** | **Expected primary category** | **Reason** |
| --- | --- | --- |
| completed suicide, one suspected drug, no other information | none_min | index PT only, no informative indication |
| completed suicide and co-suspected oxycodone | cat5 | opioid from a different group |
| completed suicide and a second benzodiazepine only | none_min | a drug of the same class does not contribute |
| completed suicide and TOXICITY TO VARIOUS AGENTS | cat2 | overdose term |
| completed suicide, depression as indication, alcohol and concomitant sertraline | cat1 | categories 1, 3 and 5 present; category 1 precedes in the order |
| gastrointestinal hemorrhage and concomitant aspirin | cat5 | antiplatelet agent |

#### **S1.5 Worksheets reporting results by combination**

##### **S1.5.1 Summary**

The worksheet Summary contains all summary measures shown in Figures 4–6 and Supplementary Figure S7; each row is one combination (Table A12).

**Table A12. Variables of the worksheet Summary.**

| **Variable** | **Description** |
| --- | --- |
| rank, ATC_CLASS, PT, family, n_cases | Combination number, ATC class, index event, event family, number of distinct fatal ICSRs |
| primary_[code]_n, primary_[code]_pct | Number and percentage of ICSRs whose primary category is [code] (mega, cat1–cat5, none_min, none); the eight values sum to n_cases and to 100% |
| any_cat1_pct to any_cat5_pct, any_mega_pct | Percentage of ICSRs in which the category is present; values overlap. Categories 1–5 are not assessed in highly complex reports, so these values refer to the remaining reports, expressed as a percentage of all ICSRs |
| pct_not_attributable | ICSRs with at least one alternative or contributing explanation, equal to 100 minus primary_none_pct minus primary_none_min_pct |
| pct_clinical_alternative | ICSRs with at least one clinical explanation (categories 1–5) |
| pct_not_attributable_without_otherdrug | As pct_not_attributable, without category 5 (sensitivity analysis S1) |
| pct_only_otherdrug | ICSRs in which category 5 is the only explanation (pct_not_attributable minus S1) |
| pct_minimal_info | ICSRs with minimal information (equal to primary_none_min_pct) |
| pct_also_other_class_pair | ICSRs also included in a combination of another class |
| top_in_class_drugs | Most frequent active ingredients of the class |
| top_explanations | Most frequent specific explanations (% of ICSRs) |
| top_other_drugs | Most frequent drugs contributing to category 5 (% of ICSRs) |

Table A13 reports, as an example, the distribution of primary categories for combination 8 (direct factor Xa inhibitors and gastrointestinal hemorrhage; 5,104 deaths). At least one explanation was documented in 62.5% of ICSRs (100 − 31.2 − 6.3). Without category 5, the proportion was 15.3%, so co-exposure to another drug with the same risk was the only explanation in 47.2%. Category 5 was present in 55.9% of ICSRs, a value higher than its primary share because some of these reports also had an explanation that precedes category 5 in the order, mainly a competing condition. The most frequent contributing drugs were aspirin (46%), clopidogrel (10%) and warfarin (4%), and 44.6% of the deaths were also included in a combination of another class.

**Table A13. Primary categories in combination 8 (direct factor Xa inhibitors and gastrointestinal hemorrhage).**

| **Primary category** | **n** | **%** |
| --- | --- | --- |
| Highly complex report | 0 | 0.0 |
| Underlying disease or indication | 196 | 3.8 |
| Suicide, overdose or poisoning | 24 | 0.5 |
| Alcohol, illicit drug or toxic substance | 2 | 0.0 |
| Competing fatal condition | 557 | 10.9 |
| Other drug with the same risk | 2,409 | 47.2 |
| None identified, minimal information | 324 | 6.3 |
| None identified | 1,592 | 31.2 |
| Total | 5,104 | 100.0 |

##### **S1.5.2 Specific explanations**

The worksheet Specific explanations reports the individual explanations within each category; each row is one explanation within one combination (661 rows). The variables are rank (combination number), category (name of the category), explanation (rule label from the worksheet Rules for categories 1–4, or group name from the worksheet Drug lexicons for category 5), n (number of ICSRs) and pct (percentage of the ICSRs of the combination). Explanations are not mutually exclusive. The three most frequent explanations form the line “Main explanations” in Figures 4–6. For combination 8, the most frequent explanations were antiplatelet agents (2,446 ICSRs; 47.9%), other anticoagulants (373; 7.3%), non-steroidal anti-inflammatory drugs (275; 5.4%), selective serotonin or serotonin–norepinephrine reuptake inhibitors (249; 4.9%) and stroke (227; 4.4%).

##### **S1.5.3 Sensitivity**

The worksheet Sensitivity reports, for each combination, the percentage of ICSRs with at least one alternative or contributing explanation in the main analysis (main) and in sensitivity analyses S1–S5 (Table A14).

**Table A14. Variables of the worksheet Sensitivity and range of differences from the main analysis across the 30 combinations.**

| **Variable** | **Analysis** | **Difference from main analysis (percentage points)** |
| --- | --- | --- |
| main | main analysis | – |
| S1_without_otherdrug | S1 | 0 to −83.2 |
| S2_otherdrug_suspects_only | S2 | 0 to −6.4 |
| S3_stricter_nonattributable | S3 | 0 to −1.7 |
| S4_no_nonattributable_rule | S4 | 0 to −9.9 |
| S5_assessable_only | S5 | 0 to +8.1 |

For combination 1 (benzodiazepine derivatives and completed suicide), the percentage was 97.3% in the main analysis, 49.8% in S1, 97.1% in S2, 97.3% in S3 and S4, and 99.8% in S5; about half of the explanations therefore depended on co-exposure to another drug, mostly co-suspected. For combination 30 (natural opium alkaloids and fatigue), S1 and S2 did not change the result (98.3%), because category 5 is not assessed for non-specific symptoms. When the complexity rule was not applied (S4), the clinical rules identified an explanation in 90.4% of ICSRs, reflecting the large number of terms recorded in highly complex reports.

##### **S1.5.4 Table S (manuscript)**

The worksheet Table S (manuscript) reproduces Supplementary Table S7, with abbreviated class names and values rounded to one decimal (Table A15).

**Table A15. Correspondence between the columns of Supplementary Table S7 and the variables of the worksheet Summary.**

| **Column of Supplementary Table S7** | **Variable** |
| --- | --- |
| Rank; ATC class (level 4); Event (MedDRA PT); Fatal ICSRs, n | rank; ATC_CLASS; PT; n_cases |
| Main in-class drugs | top_in_class_drugs |
| With ≥1 alternative or contributing explanation, % | pct_not_attributable |
| Clinical alternative explanation, % | pct_clinical_alternative |
| Highly complex report, % | any_mega_pct |
| Without “other drug” category (S1), % | pct_not_attributable_without_otherdrug |
| Minimal information, % | pct_minimal_info |
| Also counted under another class, % | pct_also_other_class_pair |
| Main explanations | three most frequent rows of the worksheet Specific explanations |

##### **S1.5.5 Independent check**

The worksheet Independent check compares five percentages calculated by the analysis code with the same percentages obtained by direct text search in the FAERS tables (Table A16). For this comparison, the analysis code was run without the complexity rule (as in S4), so that both calculations include all reports. The analysis is stopped if any difference reaches one percentage point.

**Table A16. Independent recomputation of selected percentages.**

| **Combination** | **Quantity** | **Independent calculation, %** | **Analysis code, %** | **Difference, percentage points** |
| --- | --- | --- | --- | --- |
| 25 | anticoagulant co-exposure, any role | 92.26 | 92.26 | 0.00 |
| 8 | antiplatelet co-exposure, any role | 47.92 | 47.92 | 0.00 |
| 14 | pulmonary hypertension, PT or indication | 93.66 | 93.66 | 0.00 |
| 1 | overdose or poisoning PT | 31.67 | 31.66 | −0.01 |
| 1 | alcohol in the drug field | 11.36 | 11.36 | 0.00 |

##### **S1.5.6 Complex-report cluster**

The worksheet Complex-report cluster describes the 5,297 distinct ICSRs classified as highly complex (Table A17). The variables are characteristic and value.

**Table A17. Characteristics of highly complex reports.**

| **Characteristic** | **Value** |
| --- | --- |
| Distinct highly complex ICSRs | 5,297 |
| Reporter country (five most frequent) | Canada 4,516; Portugal 195; United Kingdom 132; Germany 114; United States 81 |
| Canada, n (%) | 4,516 (85%) |
| Canada, year of report | 2017: 1; 2018: 3; 2019: 14; 2020: 45; 2021: 56; 2022: 158; 2023: 270; 2024: 1,435; 2025: 1,931; 2026: 603 |
| Canada, sex | female 3,462; missing 775; male 279 |
| Canada, age (five most frequent values) | missing 1,142; 43 years 903; 44 years 862; 40 years 788; 80 years 195 |
| Canada, median number of suspected ingredients and PTs | 49 and 45 |
| Canada, median Jaccard index of PT lists, highly complex reports | 0.12 |
| Canada, median Jaccard index of PT lists, other reports | 0.00 |

The Jaccard index measures the overlap between the PT lists of two reports (0, no common term; 1, identical lists) and was computed on 3,000 random pairs of reports with a fixed seed. The concentration of these reports in one country and in recent years, the recurrence of a few age values and the overlap of their PT lists are consistent with repeated submissions concerning a limited number of patients, which are not merged by deduplication on CASEID. Highly complex reports accounted for 74–89% of the ICSRs in six combinations with non-specific index events (combinations 21–24, 27 and 30).

##### **S1.5.7 Shared deaths and Shared deaths matrix**

Because a report may include several suspected classes and several events, the same death can be included in more than one combination; 32.3% of the 84,980 deaths were included in two or more combinations. The worksheet Shared deaths reports, for each combination, the number of deaths (n deaths), the percentage also included in any other combination (% also in another pair (any)) and the percentage also included in a combination of another class (% also under another drug class, equal to pct_also_other_class_pair). For combination 1, these percentages were 73.7% and 70.3%, mainly because of overlap with the other suicide-related combinations.

The worksheet Shared deaths matrix reports, in row *i* and column *j*, the percentage of the deaths of combination *i* that are also included in combination *j*. The matrix is not symmetric because each row has its own denominator. For example, 44.3% of the 5,104 deaths in combination 8 (direct factor Xa inhibitors and gastrointestinal hemorrhage) are also included in combination 25 (aspirin and gastrointestinal hemorrhage), whereas 86.2% of the 2,624 deaths in combination 25 are also included in combination 8; both values refer to the same 2,262 deaths.

##### **S1.5.8 In-class drugs**

The worksheet In-class drugs reports, for each combination, the most frequent active ingredients of the class, as a percentage of the ICSRs of the combination (variables rank, ATC class, event and top in-class products). Percentages may exceed 100% in total because a report may include more than one ingredient of the same class. Selected examples are shown in Table A18.

**Table A18. Most frequent in-class active ingredients in selected combinations.**

| **Combination** | **Active ingredients (% of ICSRs)** |
| --- | --- |
| 1. Benzodiazepine derivatives, completed suicide | alprazolam 38; clonazepam 27; lorazepam 20; diazepam 18; temazepam 7 |
| 8. Direct factor Xa inhibitors, gastrointestinal hemorrhage | rivaroxaban 91; apixaban 10 |
| 9. Systemic corticosteroids (A01AC), pneumonia | dexamethasone 49; hydrocortisone 29; prednisolone 27; triamcinolone acetonide 13 |
| 17. Platelet aggregation inhibitors excluding heparin, dyspnea | treprostinil 44; selexipag 23; epoprostenol 22; clopidogrel 7; iloprost 6 |

The worksheet allows the content of each class to be verified. For example, combination 17 consists mainly of prostacyclin analogues and receptor agonists used for pulmonary arterial hypertension rather than antiplatelet agents.

#### **S1.6 Case-level worksheet**

The worksheet Cases + evidence contains one record for each ICSR within each combination (133,405 records; Table A19). All results in worksheets 6–9 and 11–14 are counts of these records. The same table is available in the code repository as Fig5b_alternative_causes_cases_evidence.csv.gz.

**Table A19. Variables of the worksheet Cases + evidence.**

| **Variable** | **Description** |
| --- | --- |
| rank, ATC_CLASS, PT_INDEX, family | Combination number, ATC class, index event and event family |
| PRIMARYID, CASEID | FAERS identifiers of the retained (most recent) version of the case |
| YEAR | Year of FDA receipt of the retained version |
| AGE_YEARS, SEX, REPORTER_COUNTRY | Age in years, sex and reporter country |
| OCCP_COD | Reporter qualification (MD, physician; PH, pharmacist; OT, other health professional; CN, consumer; LW, lawyer) |
| n_suspect_ingredients, n_PT_all | Number of distinct suspected active ingredients and of PTs in the report |
| cat1 to cat5, mega | Presence of the category (TRUE or FALSE) |
| cat1_detail to mega_detail | Names of the explanations identified, separated by semicolons |
| cat1_evidence to mega_evidence | PT, indication or drug (with role) that triggered the category; up to 12 items are listed |
| cat5_ingredients | Active ingredients contributing to category 5 |
| primary, primary_label | Primary category (code and name) |
| any_alternative | TRUE if any of categories 1–5 is present |
| not_attributable | TRUE if any of categories 1–5 or a highly complex report is present |
| also_in_other_class_pair | TRUE if the same ICSR is included in a combination of another class |

Table A20 reports one record of combination 8 as an example. The report was classified as a competing fatal condition (necrotising fasciitis, classified as sepsis or serious infection). Two other drugs with a bleeding risk were also recorded, concomitant prednisolone and co-suspected phenprocoumon; because category 4 precedes category 5 in the order, the primary category is category 4.

**Table A20. Example record of the worksheet Cases + evidence (combination 8, direct factor Xa inhibitors and gastrointestinal hemorrhage).**

| **Variable** | **Value** |
| --- | --- |
| PRIMARYID | 98911935 |
| YEAR; AGE_YEARS; SEX; REPORTER_COUNTRY; OCCP_COD | 2015; 67; M; DE; MD |
| n_suspect_ingredients; n_PT_all | 2; 14 |
| cat1; cat2; cat3; mega | FALSE |
| cat4; cat4_detail | TRUE; Sepsis/serious infection |
| cat4_evidence | PT: NECROTISING FASCIITIS |
| cat5; cat5_detail | TRUE; Anticoagulant; Systemic corticosteroid |
| cat5_evidence | DRUG[C]: PREDNISOLONE -> Systemic corticosteroid; DRUG[SS]: PHENPROCOUMON -> Anticoagulant |
| primary; primary_label | cat4; Competing fatal condition in the report |
| any_alternative; not_attributable | TRUE; TRUE |
| also_in_other_class_pair | FALSE |

#### **S1.7 Worked example**

This example traces one ICSR (PRIMARYID 75538303) from the summary measures of combination 1 to the rules that determined its classification.

In the worksheet Summary, combination 1 (benzodiazepine derivatives and completed suicide) includes 11,587 deaths, of which 97.3% had at least one alternative or contributing explanation and 49.8% had at least one explanation other than co-exposure to another drug with the same risk. In the worksheet Cases + evidence, the 11,587 records with rank equal to 1 include 11,271 records with not_attributable equal to TRUE (97.3%).

The ICSR concerned a 25-year-old woman, reported in 2015 in the United Kingdom by a health professional other than a physician or pharmacist, with seven suspected active ingredients and two PTs. Four categories were identified (Table A21). The primary category is category 1, which precedes the others in the order; the remaining categories contribute to the bars of Figures 4–6.

**Table A21. Categories identified in ICSR 75538303 (combination 1) and the corresponding rules.**

| **Category** | **Evidence** | **Origin** |
| --- | --- | --- |
| cat1, psychiatric disorder (indication) | IND: ANXIETY; IND: DEPRESSION | rule U13_PSYCHIATRIC_INDICATION, assessed in the family SUICIDE |
| cat2, toxicity to various agents or overdose | PT: INTENTIONAL OVERDOSE | rule S01_POISONING_PT (term OVERDOSE) |
| cat3, alcohol | DRUG[SS]: ALCOHOL | rule A01_ALCOHOL (exact match) |
| cat5, antidepressant | DRUG[SS]: ESCITALOPRAM OXALATE; DRUG[SS]: FLUOXETINE; DRUG[SS]: NORTRIPTYLINE | groups SSRI and TCA_MAOI of the CNS lexicon, different from the group of the class (BZD) |

The same ICSR is also included in combination 4 (selective serotonin reuptake inhibitors and completed suicide), as indicated by also_in_other_class_pair. In that combination, escitalopram and fluoxetine belong to the class under study and do not contribute to category 5, whereas nortriptyline and the benzodiazepine do; the corresponding record reports cat5_detail as “Antidepressant; Benzodiazepine”.

#### **S1.8 Recalculation of reported percentages and notes on interpretation**

All percentages can be recalculated from the worksheet Cases + evidence with standard spreadsheet functions. For a given combination, the denominator is the number of records with the corresponding rank (equal to n_cases), and the numerator is the number of those records with the variable of interest equal to TRUE. For example, for combination 8, 3,188 of 5,104 records have not_attributable equal to TRUE (62.5%), and 2,446 have cat5_detail containing “Antiplatelet” (47.9%). In Microsoft Excel, the first value is obtained as =100*COUNTIFS('Cases + evidence'!A:A,8,'Cases + evidence'!AI:AI,TRUE)/COUNTIF('Cases + evidence'!A:A,8), where column A contains rank and column AI contains not_attributable. Counts of distinct deaths across combinations require counting distinct PRIMARYID values rather than records.

The following points should be considered when interpreting the data:

1. Categories are not mutually exclusive, and their percentages may sum to more than 100%; primary categories are mutually exclusive and sum to 100%.
2. Category 5 is not assessed for malignant neoplasm progression, dyspnea and non-specific symptoms, and a value of 0% for these combinations reflects the definition.
3. Categories 1–5 are not assessed in highly complex reports; sensitivity analysis S4 reports the results obtained when they are assessed.
4. Co-exposure to another drug with the same risk indicates possible co-attribution and does not exclude a contribution of the class under study; sensitivity analysis S1 provides the estimate without this category.
5. Because deaths may be included in more than one combination, n_cases values should not be summed across combinations.
6. Variable names containing “not_attributable” denote the presence of at least one documented alternative or contributing explanation and do not imply that the death is unrelated to the drug.
7. Evidence variables list up to 12 items; category flags and all counts are based on the complete report.
