## Supplementary material for "Alternative explanations for death in 1.3 million fatal reports to the Food and Drug Administration Adverse Event Reporting System, 2015–2026"

**Supplementary Figures**

**Figure S1.** Exposure circumstances by ATC class, older adults (≥65 years)

**Figure S2.** Exposure circumstances by ATC class, pediatric patients (≤17 years)

**Figure S3.** Co-reported clinical events across the 30 most frequent ATC classes

**Figure S4.** Co-reported clinical events by ATC class, older adults

**Figure S5.** Co-reported clinical events by ATC class, pediatric patients

**Figure S6.** Co-reported clinical events by ATC class and sex

**Figure S7.** Alternative explanations in the 30 most frequent class–event combinations (summary)

**Figure S8.** Cases with one suspected drug and at most one indication

**Figure S9.** ATC classes and clinical events in young adults (18–29 years)

**Figure S10.** Exposure circumstances by ATC class, young adults

**Supplementary Tables**

**Table S1.** READUS-PV checklist

**Table S2.** ATC classes reported with a descriptive label

**Table S3.** MedDRA preferred terms defining the exposure circumstances

**Table S4.** Rules used to identify alternative explanations for death

**Table S5.** Adaptation of the rules to the case-level assessment of all fatal reports

**Table S6.** Alternative explanations in all fatal reports: sensitivity analyses and ATC classes

**Table S7.** Alternative explanations in the 30 most frequent class–event combinations

**Separate files**

**Data S1.** Case-level evidence for the 30 class–event combinations (Excel workbook)

**Appendix S1.** Guide to Supplementary Data S1

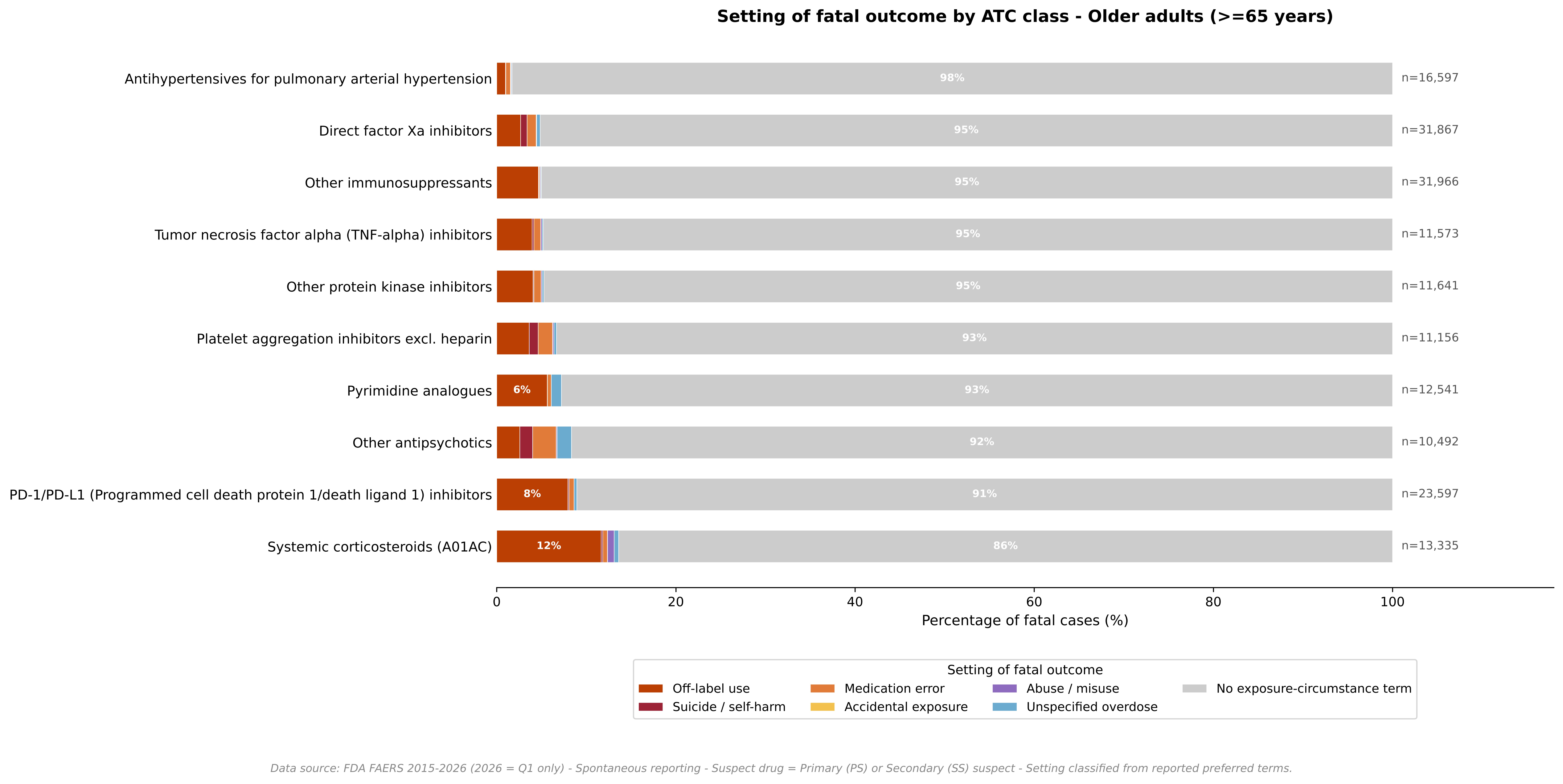

**Figure S1.** Distribution of reported exposure circumstances across Anatomical Therapeutic Chemical (ATC) classes in older adults (≥65 years) with death recorded as an outcome.

*Legend: Each stacked bar represents one of the ten most frequently reported Anatomical Therapeutic Chemical (ATC) classes in the older adult cohort. Colored segments indicate the percentage of cases assigned to each of seven reported exposure categories: suicide or self-harm, medication error, accidental exposure, abuse or misuse, off-label use, unspecified overdose, and no exposure-circumstance term (normal use or circumstances not reported). Each case is assigned to the first applicable category in this order; the PTs defining each category are listed in Supplementary Table S3. The categories are identified in the legend below the chart. Suspected drugs were defined as those classified as primary suspect (PS) or secondary suspect (SS). The number of distinct cases (n) for each ATC class is displayed to the right of the corresponding bar. Class names followed by an ATC code are descriptive labels (Supplementary Table S2).*

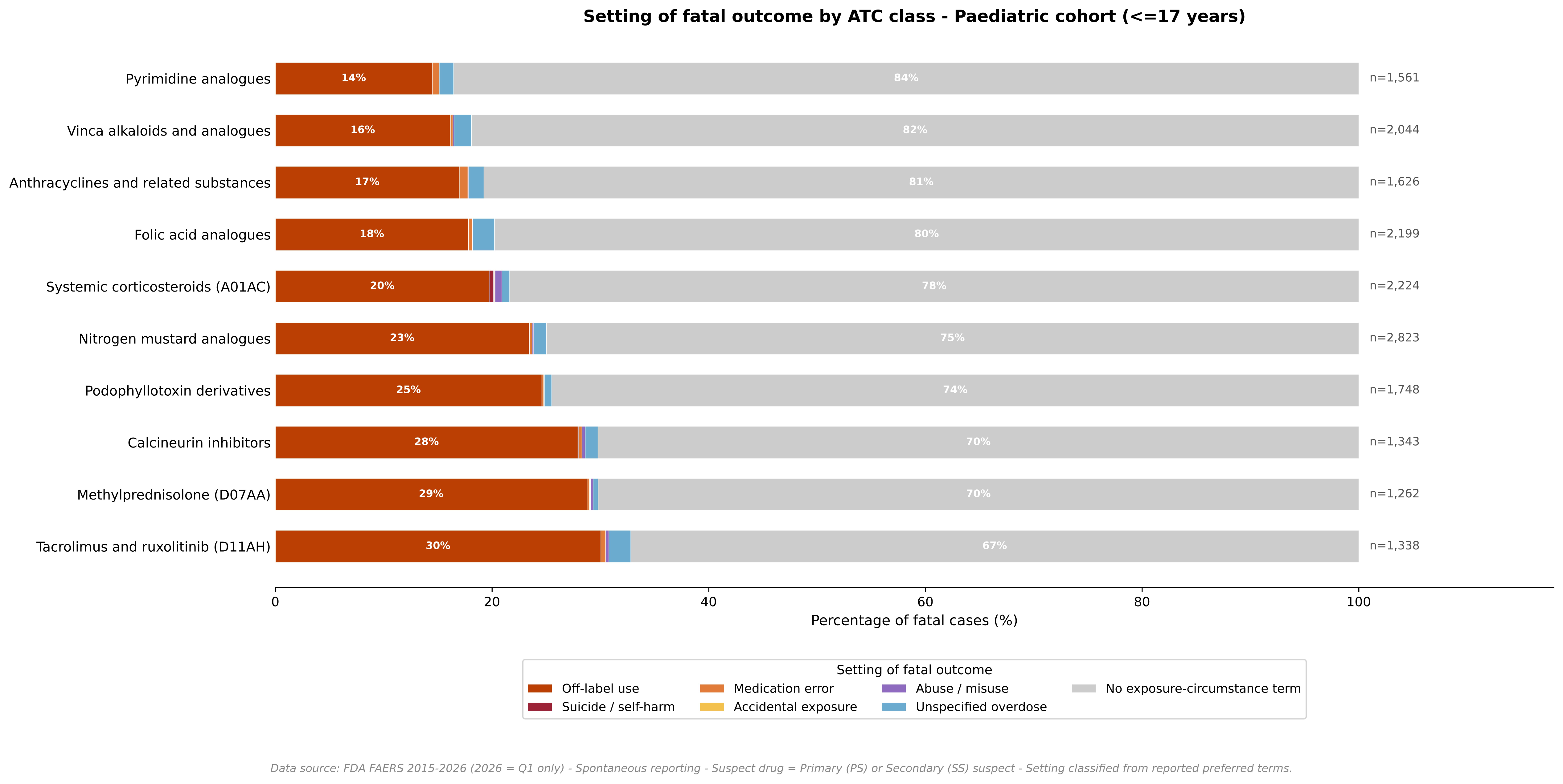

**Figure S2.** Distribution of reported exposure circumstances across Anatomical Therapeutic Chemical (ATC) classes in pediatric patients (≤17 years) with death recorded as an outcome.

*Legend: Each stacked bar represents one of the ten most frequently reported Anatomical Therapeutic Chemical (ATC) classes in the pediatric cohort. Colored segments indicate the percentage of cases assigned to each of seven reported exposure categories: suicide or self-harm, medication error, accidental exposure, abuse or misuse, off-label use, unspecified overdose, and no exposure-circumstance term (normal use or circumstances not reported). Each case is assigned to the first applicable category in this order; the PTs defining each category are listed in Supplementary Table S3. The categories and color coding are consistent with Supplementary Figure S1, with the legend displayed below the chart. Suspected drugs were defined as those classified as primary suspect (PS) or secondary suspect (SS). The number of distinct cases (n) for each ATC class is displayed to the right of the corresponding bar. Class names followed by an ATC code are descriptive labels (Supplementary Table S2).*

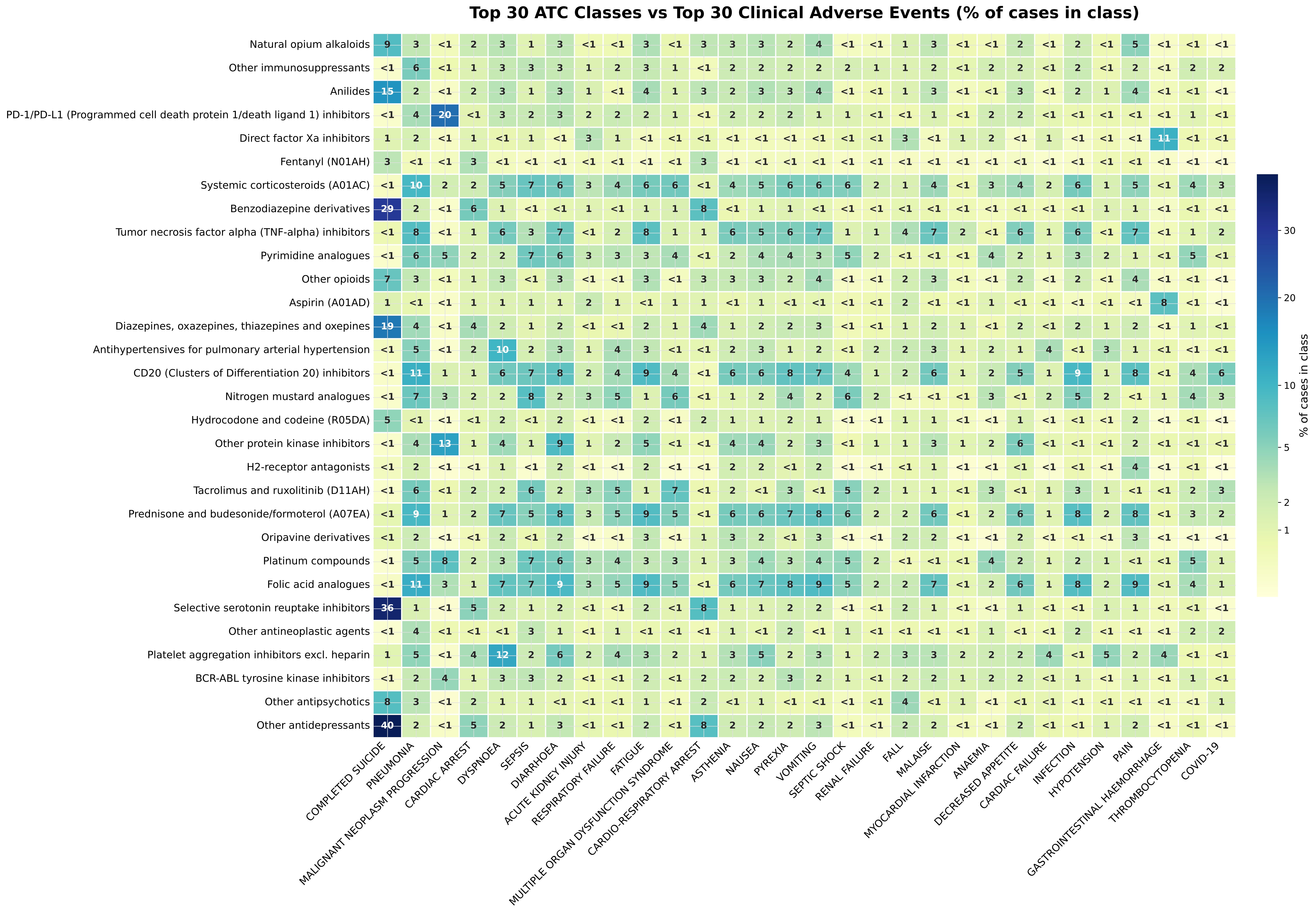

**Figure S3.** Distribution of co-reported clinical adverse events across the 30 most frequently reported ATC classes in FAERS cases with death recorded as an outcome, across all age groups.

*Legend: The heatmap displays the 30 most frequently reported ATC classes (rows) and the 30 most frequently co-reported clinical adverse events (columns). Each cell represents the percentage of distinct cases involving a suspected drug from the corresponding ATC class in which the specified AE was reported. The denominator of each row is the number of distinct cases with a suspected drug of that class. Cell values and color intensity indicate the percentage, with the color scale shown on the right. To focus on clinical AEs, nonclinical reporting PTs were excluded, including “Death,” off-label use, therapeutic errors, drug abuse, drug dependence, and other nonclinical terms, according to the predefined exclusion list. Class names followed by an ATC code are descriptive labels (Supplementary Table S2).*

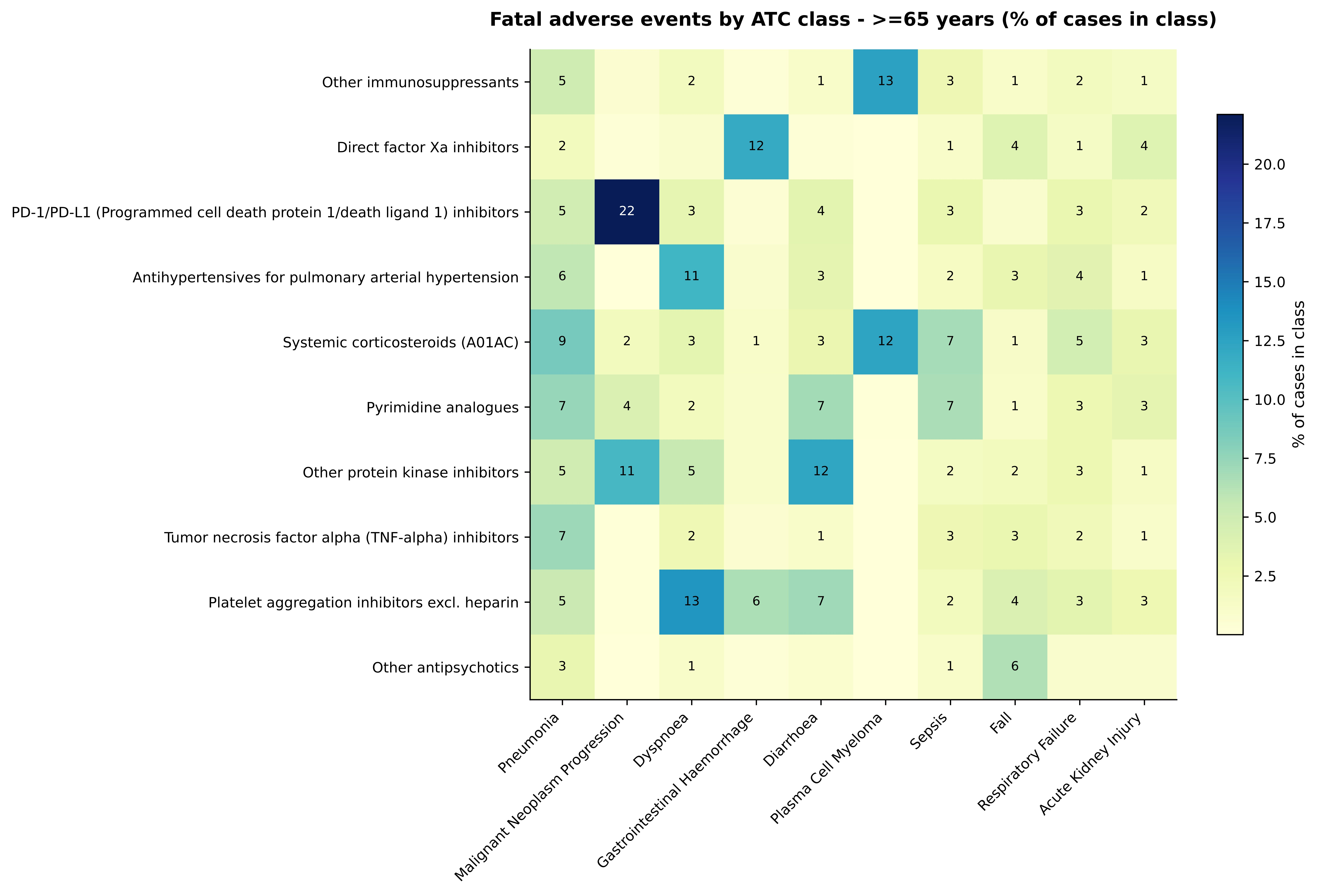

**Figure S4.** Distribution of co-reported clinical adverse events across ATC classes in older adults (≥65 years) with death recorded as an outcome.

*Legend: The heatmap displays the ten most frequently reported Anatomical Therapeutic Chemical (ATC) classes (rows) and the most frequently co-reported clinical adverse events (columns) among older adults aged ≥65 years. Each cell represents the percentage of distinct cases involving a suspected drug from the corresponding ATC class in which the specified adverse event was reported. Clinical AEs excluded:“Death,” off-label use, therapeutic errors, drug abuse, drug dependence, and other nonclinical reporting PTs. Suspected drugs were defined as those classified as primary suspect (PS) or secondary suspect (SS). Class names followed by an ATC code are descriptive labels (Supplementary Table S2).*

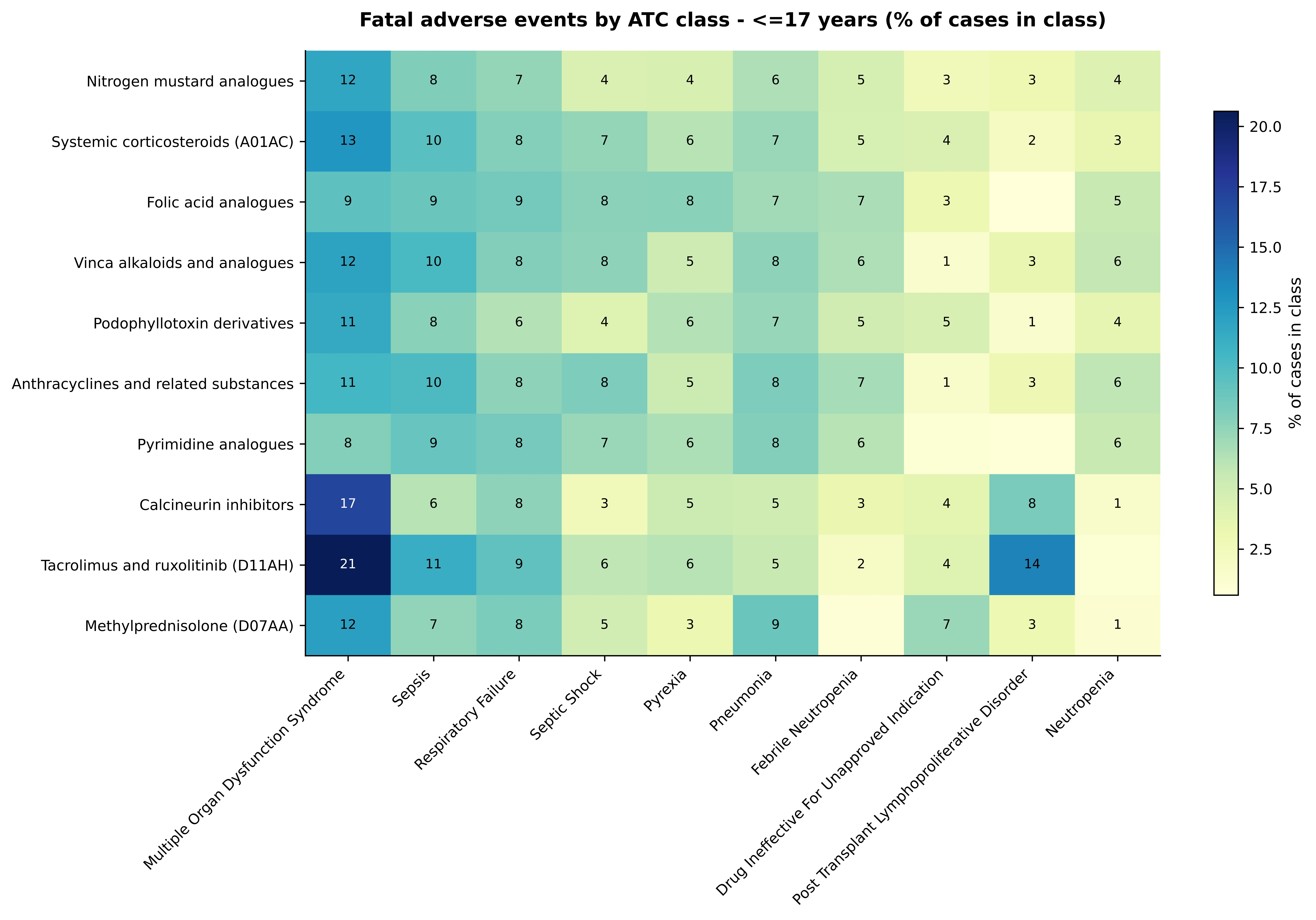

**Figure S5.** Distribution of co-reported clinical adverse events across ATC classes in pediatric patients (≤17 years) with death recorded as an outcome.

*Legend: The heatmap displays the ten most frequently reported Anatomical Therapeutic Chemical (ATC) classes (rows) and the most frequently co-reported clinical adverse events (columns) among pediatric patients aged ≤17 years. Each cell represents the percentage of distinct cases involving a suspected drug from the corresponding ATC class in which the specified adverse event was reported. Clinical AEs excluded:“Death,” off-label use, therapeutic errors, drug abuse, drug dependence, and other nonclinical reporting PTs. Suspected drugs were defined as those classified as primary suspect (PS) or secondary suspect (SS). Class names followed by an ATC code are descriptive labels (Supplementary Table S2).*

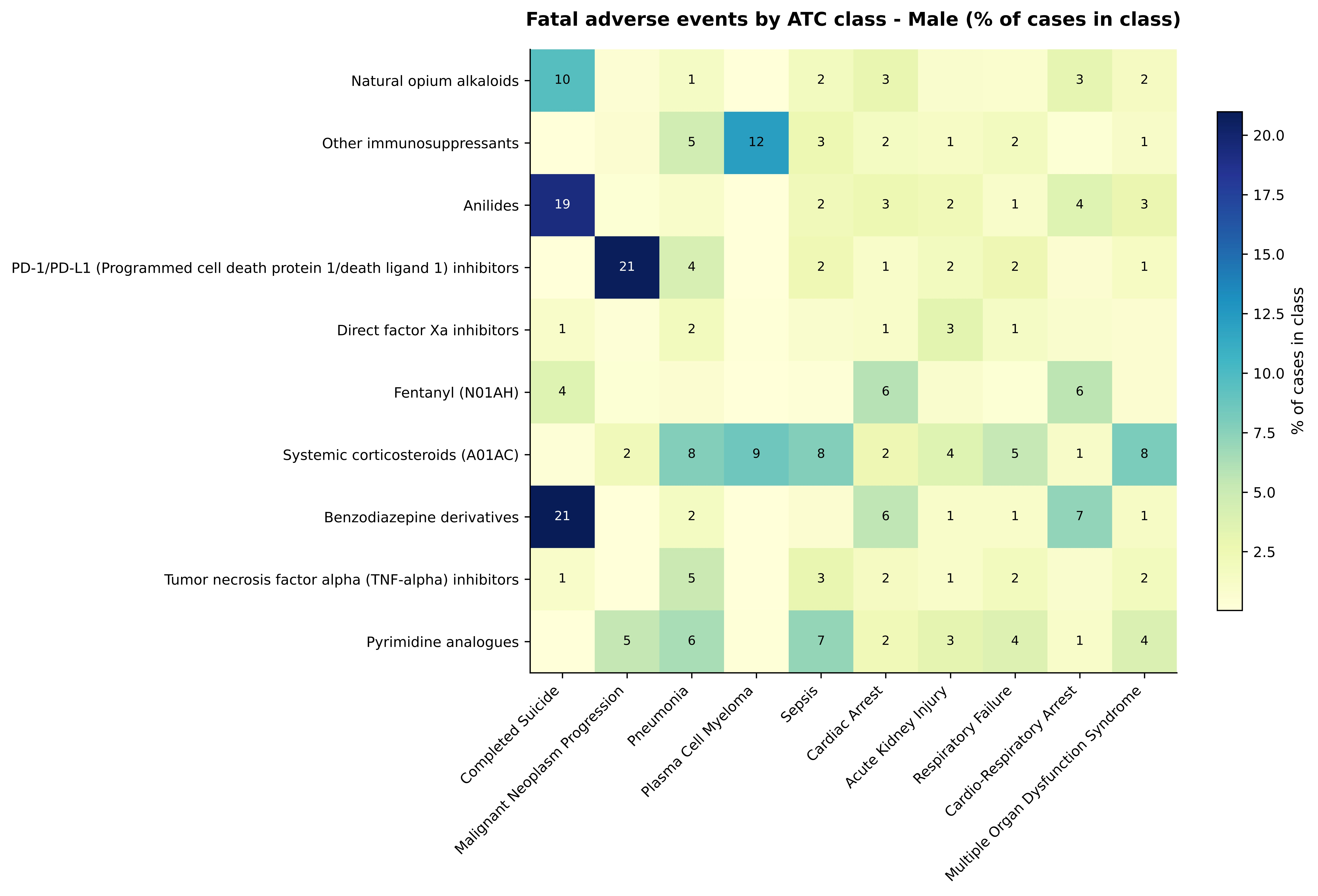

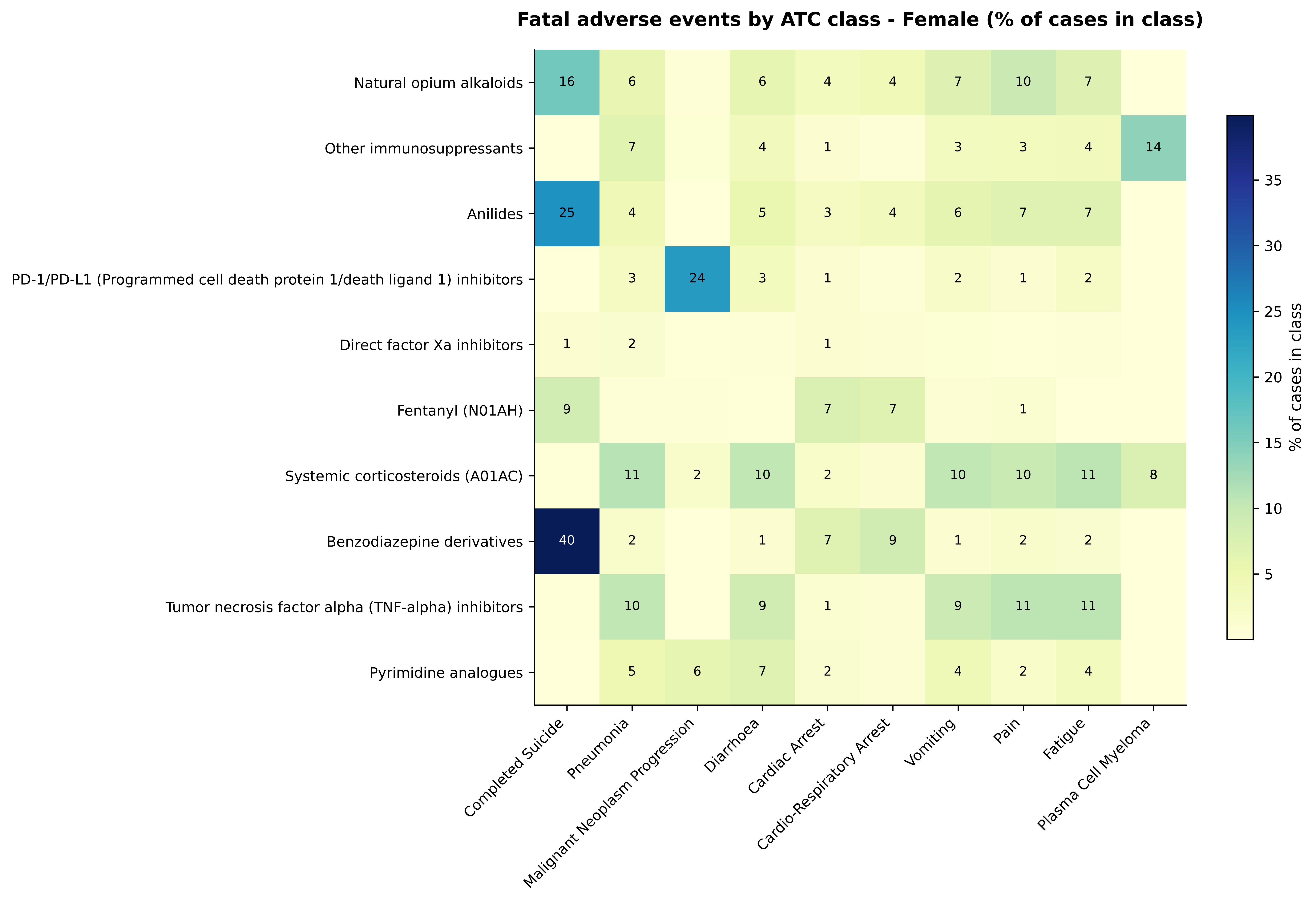

**Figure S6.** Distribution of co-reported clinical adverse events across ATC classes stratified by sex with death recorded as an outcome.

*Legend: The heatmap displays the ten most frequently reported Anatomical Therapeutic Chemical (ATC) classes (rows) and the most frequently co-reported clinical adverse events (columns) among male (a) and female (b) patients. Cases with missing or unknown sex (15.4% overall) are not included. Each cell represents the percentage of distinct cases involving a suspected drug from the corresponding ATC class in which the specified adverse event was reported. Clinical AEs excluded:“Death,” off-label use, therapeutic errors, drug abuse, drug dependence, and other nonclinical reporting PTs. Suspected drugs were defined as those classified as primary suspect (PS) or secondary suspect (SS). Class names followed by an ATC code are descriptive labels (Supplementary Table S2).*

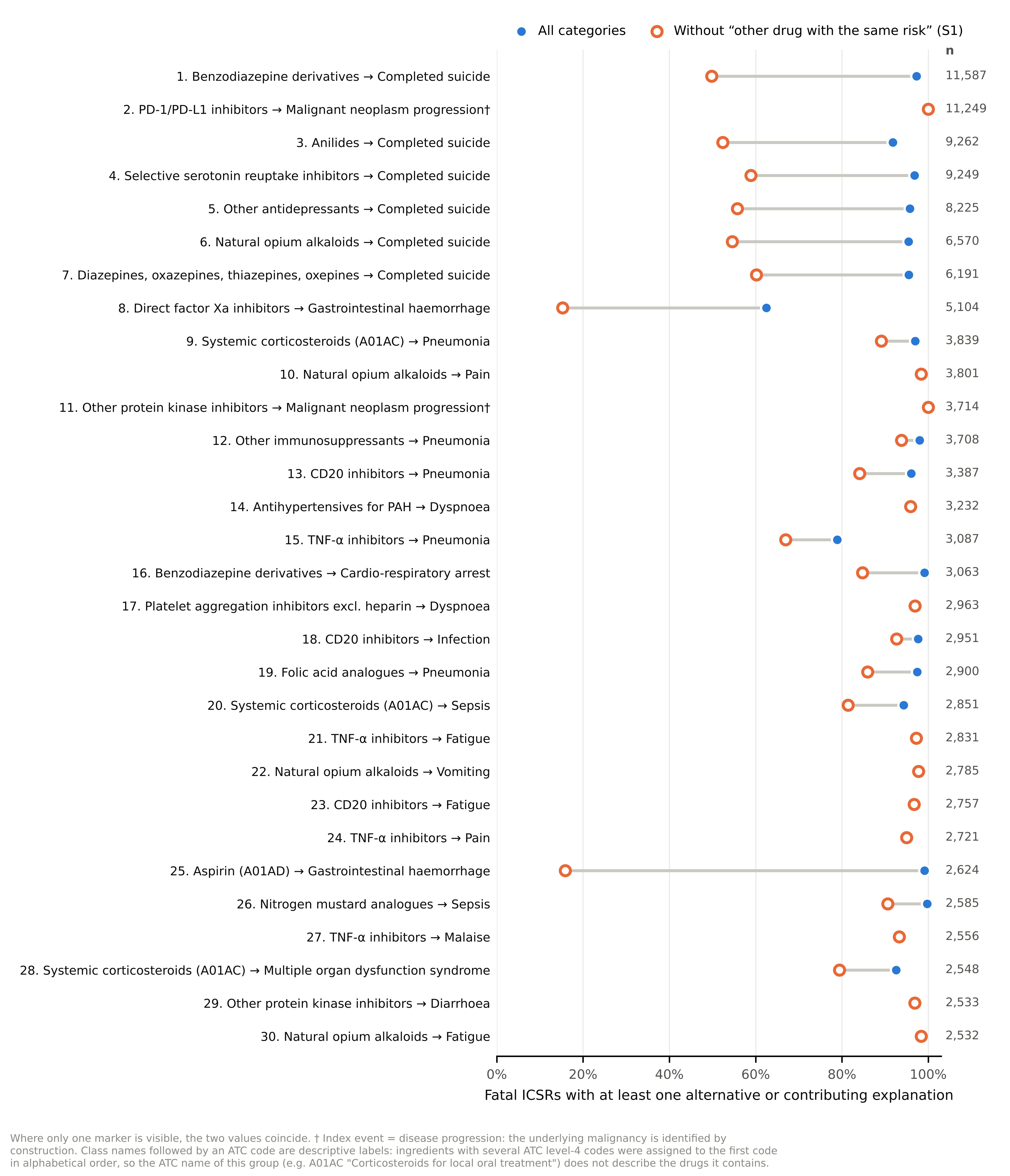

**Figure S7.** Fatal ICSRs with at least one alternative or contributing explanation in the 30 most frequent ATC class–event combinations, with and without co-exposure to another drug with the same risk.

*Legend: Filled markers, all six categories of explanation; open markers, without the category ‘other drug with the same risk’ (sensitivity analysis S1); where only one marker is visible, the two values coincide. n, number of fatal ICSRs per combination; the same death can appear in more than one combination. † Index event = disease progression: the underlying malignancy is identified by construction. Class names followed by an ATC code are descriptive labels (Supplementary Table S2). Explanations were derived from structured ICSR fields with pre-specified rules (main text, Section 2.5); the explanations found in each combination are shown in Figures 4–6 of the main text.*

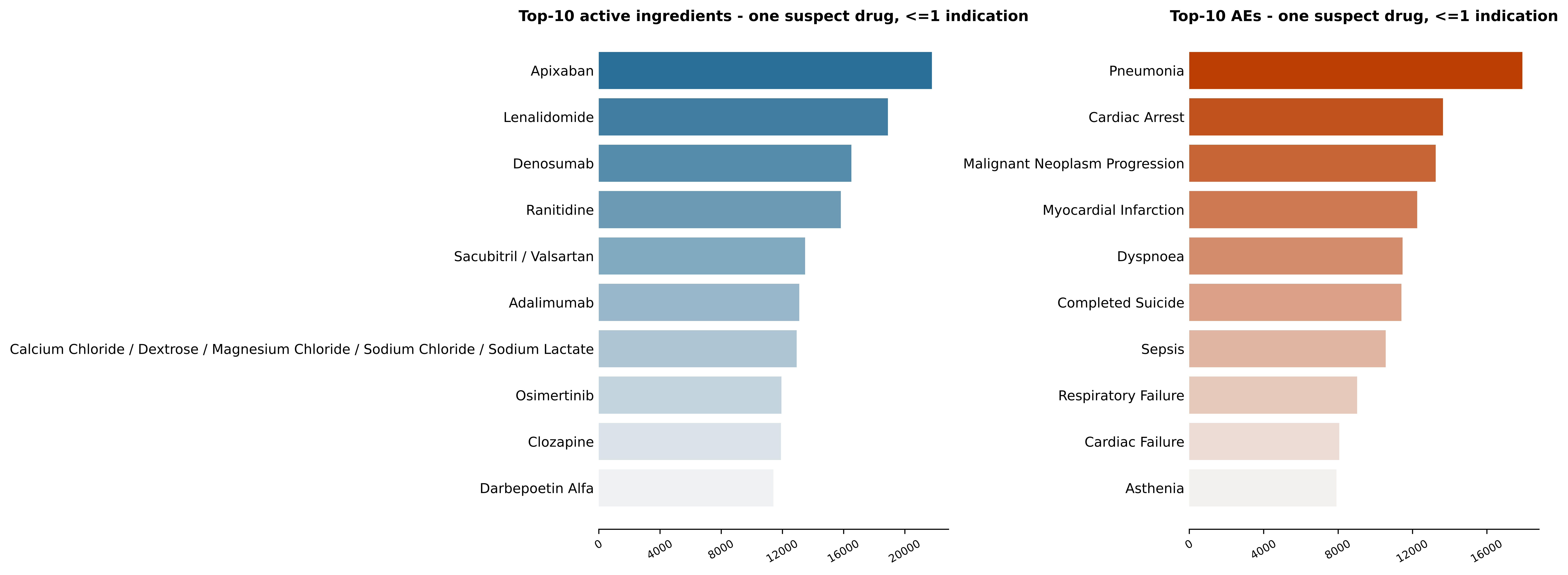

**Figure S8.** Most frequently reported suspected drugs and co-reported clinical AEs in cases with a single suspected drug and no more than one recorded therapeutic indication.

*Legend: The figure comprises two side-by-side horizontal bar charts restricted to FAERS cases with death recorded as an outcome in which exactly one drug was classified as primary suspect (PS) or secondary suspect (SS) and no more than one therapeutic indication was recorded in the INDI dataset. The left panel displays the ten most frequently reported suspected drugs in this subgroup, while the right panel shows the ten most frequently co-reported clinical AEs. The number of recorded therapeutic indications was used as a proxy for limited documented comorbidity information. Indication terms such as ‘Product used for unknown indication’ were counted as recorded indications. However, these selection criteria do not establish that patients were receiving monotherapy or had no underlying comorbidities. Class names followed by an ATC code are descriptive labels (Supplementary Table S2).*

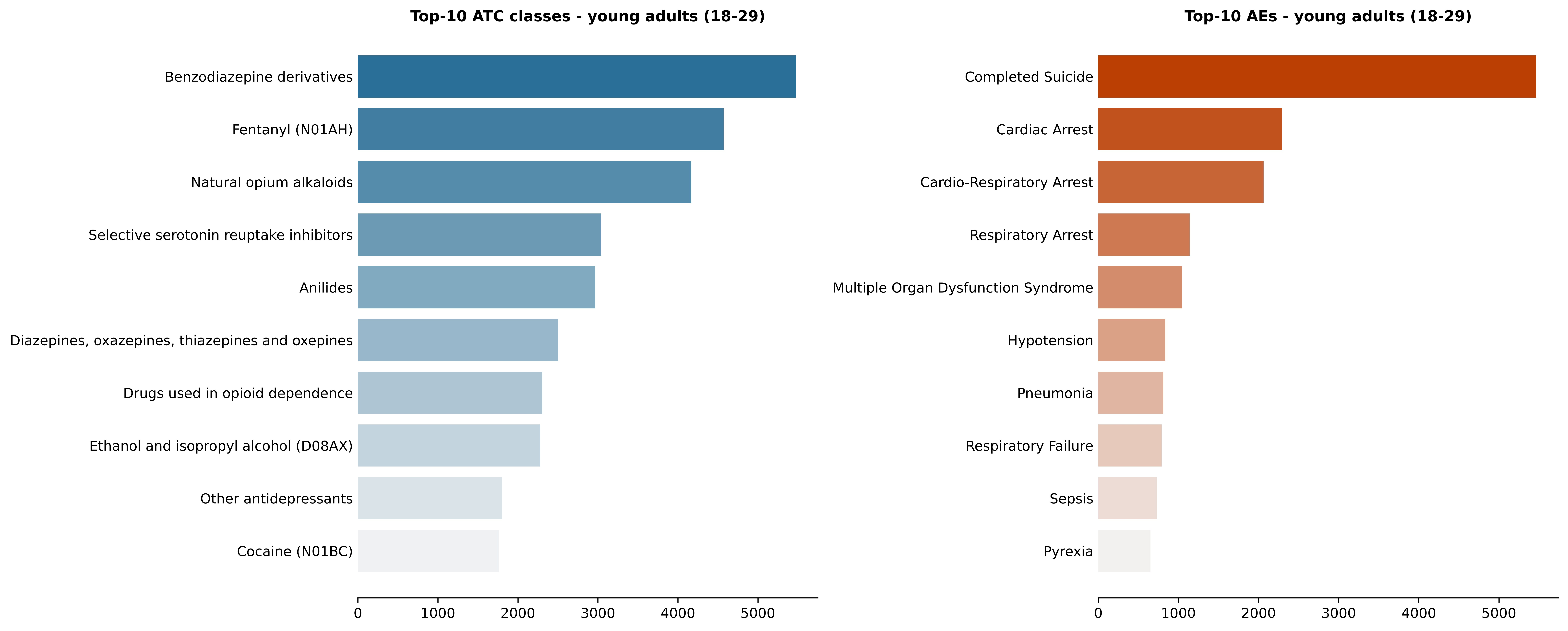

**Figure S9.** Most frequently reported ATC classes and co-reported clinical adverse events among young adults (18–29 years) with death recorded as an outcome.

*Legend: The figure comprises two side-by-side horizontal bar charts restricted to young adults aged 18–29 years. The left panel displays the ten most frequently reported ATC classes, while the right panel shows the ten most frequently co-reported clinical AEs. Both panels are ranked by the number of distinct cases, with case counts displayed next to each bar. Class names followed by an ATC code are descriptive labels (Supplementary Table S2).*

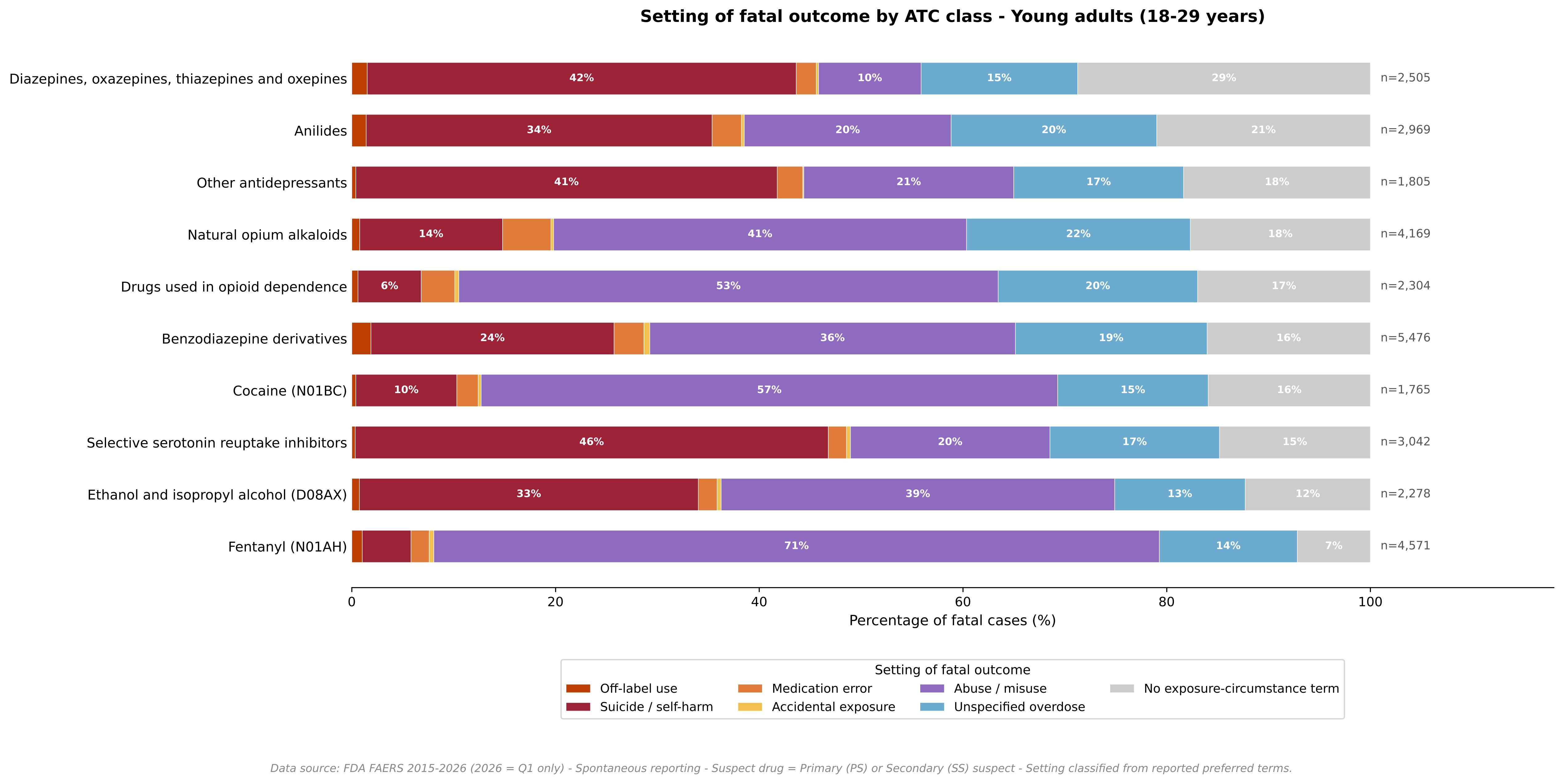

**Figure S10.** Distribution of reported exposure circumstances across ATC classes in young adults (18–29 years) with death recorded as an outcome.

*Legend: Each stacked bar represents one of the ten most frequently reported Anatomical Therapeutic Chemical (ATC) classes among young adults aged 18–29 years. Colored segments indicate the percentage of cases assigned to each of seven reported exposure categories: suicide or self-harm, medication error, accidental exposure, abuse or misuse, off-label use, unspecified overdose, and no exposure-circumstance term (normal use or circumstances not reported). Each case is assigned to the first applicable category in this order; the PTs defining each category are listed in Supplementary Table S3. Suspected drugs were defined as those classified as primary suspect (PS) or secondary suspect (SS). The number of distinct cases (n) for each ATC class is displayed to the right of the corresponding bar. Class names followed by an ATC code are descriptive labels (Supplementary Table S2).*

**Supplementary Table S1. The READUS-PV checklist**

*Study: Alternative explanations for death in 1.3 million fatal reports to the FDA Adverse Event Reporting System, 2015–2026. Descriptive analysis: items specific to disproportionality analysis are marked N/A. READUS-PV was developed for disproportionality analyses; its items on data description, pre-processing, case-by-case analysis, and reporting were applied to this descriptive study.*

| **Section and topic** | **Item #** | **Checklist item** | **Location where item is reported** |
| --- | --- | --- | --- |
| **Title** | | | |
|  | 1a | If disproportionality analyses are a prominent component of the published study, the study should be identified as a “disproportionality analysis”. The type of data and name of the database(s) should be specified. | Title (database: FAERS). N/A: not a disproportionality analysis (descriptive study). |
|  | 1b | Report the name of adverse event(s) and/or drug(s) under study, when applicable. | Title. |
| **Introduction** | | | |
| Background | 2a | Describe the drug(s) and its utilization, the nature of the adverse event(s) under study and its frequency, and the existing knowledge on the drug-event combination. | Introduction, paragraphs 1–5. N/A: no specific drug under study. |
|  | 2b | Specify the rationale for performing the analysis, e.g., as part of routine pharmacovigilance, to investigate an overall safety profile, or to assess a pre-specified hypothesis. | Introduction, last paragraph. |
|  | 2c | Explain why ICSR databases and disproportionality analysis are suitable to fill the knowledge gap. | Introduction, paragraphs 2 and 5. N/A: disproportionality analysis. |
| Objectives | 3 | State specific objectives, identifying the adverse event(s), the drug(s), and the reference group, including any pre-specified hypothesis, if applicable. | Introduction, last paragraph. |
| **Methods** | | | |
| Study design | 4a | Identify the study (i.e., “disproportionality analysis”) and the type of data used (e.g., “individual case safety reports”). | Methods, Study Design and Data Source (ICSRs). N/A: not a disproportionality analysis. |
|  | 4b | Provide an outline of the entire study design, including primary and sensitivity analyses performed, and other designs such as case-by-case analysis or literature review. | Methods, Statistical Analyses and Section 2.5 (rule-based assessment of alternative explanations for all fatal cases and for the 30 most frequent class–event combinations, with sensitivity analyses and validation). |
| Data description, access, and pre-processing | 5a | Specify the name of the database(s), the database(s) custodian, and the coverage. Specify the type/number of drugs included within the database and the thesaurus, taxonomies, or ontologies used for coding drugs and events. | Methods, Case Identification and Selection Criteria (FAERS, FDA, Q1 2015–Q1 2026; MedDRA); Variable Definitions (ATC level 4). |
|  | 5b | Specify the extraction dates and describe and justify all choices used for data pre-processing, including any data transformation or exclusion, if appropriate. | Methods, Study Design and Data Source (public data); Case Identification and Selection Criteria (download date, deduplication, outcome code “DE”); Variable Definitions (age cleaning, missing values, active ingredient, salts, ATC coverage and class-choice rule, exposure-circumstance categories). |
| Variables definition | 6a | Describe the study population, including any restriction. | Methods, Study Design and Data Source; Variable Definitions. |
|  | 6b | Describe the nature and the meaning of key variables assessed in the work. | Methods, Variable Definitions; Table 1. |
|  | 6c | Specify and justify any grouping of drugs or events. For drugs, specify and justify whether active ingredients/trade names/salts were considered and/or the selected role. | Methods, Variable Definitions (PS/SS roles and justification, active ingredients, salts and combinations, ATC classes, exposure categories; relabelled classes in Supplementary Table S2; exposure-circumstance PTs in Supplementary Table S3). |
|  | 6d | Describe any additional data source used, the type of data, and how they interact with ICSRs. | Methods, Variable Definitions (RxNorm/RxClass for ATC mapping). No other data source. |
| Statistical methods | 7a | Present any descriptive analysis performed, specifying variables investigated, statistical tests, and significance thresholds. | Methods, Statistical Analyses. |
|  | 7b | Describe the measure(s) selected for the disproportionality analysis including any threshold used to identify signals of disproportionate reporting. Explain the reason for this choice if applicable. | N/A: descriptive analysis, no disproportionality measure. |
|  | 7c | Clearly describe any sensitivity analysis and any tool to control confounding, including any restriction, subgroup, stratification, adjustment, or interaction. | Methods, Statistical Analyses (age and sex strata, subgroups); Section 2.5 (six case-level sensitivity analyses and sensitivity analyses S1–S5 of the combination-level assessment). |
|  | 7d | Specify the variables and methods used for the case-by-case analysis, including any algorithm or criteria used to assess causality, if performed. | Methods, Section 2.5 (structured fields used, six categories of explanation, case-level hierarchy and adaptations, event families, complexity thresholds, validation); Supplementary Tables S4 and S5; Supplementary Data S1 and Appendix S1. |
|  | 7e | Specify any statistical methods used for other data sources. | N/A: no other data source. |
| **Results** | | | |
| Participants | 8a | Specify the number of individual case safety reports included at each stage, including reasons for exclusion. | Methods, Case Identification and Selection Criteria; Results, first paragraph; Table 1 (cases by age group); Results, Section 3.3 (1,332,500 cases) and Section 3.5 (84,980 distinct deaths in the 30 combinations). |
|  | 8b | Provide key demographic and clinical characteristics of cases, if possible comparing cases with any appropriate reference group. | Results, first paragraph; Table 1. |
| Disproportionality analysis | 9 | Present all results including confidence intervals. Present also results of sensitivity analyses, if performed. | N/A: no disproportionality estimates. Descriptive results: Results, Figures 1–6. |
| Case-by-case analysis | 10 | Present the case-by-case analysis of key variables. Present the causality assessment, if applicable. | Results, Sections 3.3 and 3.5; Figures 3–6; Supplementary Figure S7 and Tables S6 and S7. No formal causality assessment was performed. |
| **Discussion** | | | |
| Key results | 11 | Discuss key results with reference to study objectives and contextualize them within the current literature and other consulted sources. Clearly discriminate between expected reactions and emerging safety signals. | Discussion; Strengths and Limitations (expected reactions not distinguished from emerging signals). |
| External validity | 12a | Discuss the external validity of the results to the general population. | Discussion; Strengths and Limitations (US and non-US reporting; unusual reporting patterns). |
|  | 12b | Discuss the potential relevance of results in clinical practice | Discussion, Implications and conclusions. |
|  | 12c | Propose further study designs if applicable | Discussion, Implications and conclusions. |
| Limitations | 13 | Present general limitations, making clear that disproportionality analysis alone cannot prove causation or measure incidence, and specific limitations, including confounding and reporting bias and efforts to mitigate them. | Discussion, Strengths and Limitations. |
| **Declarations** | | | |
|  | 14a | Provide the source of funding/sponsorship and the role of the funders/sponsors for the present study and for any original study on which the present article is based. | Declarations (Funding): no funding was received. |
|  | 14b | Clearly identify potential commercial and intellectual conflicts of interest (e.g., link to any drug/event investigated, whether financial, legal action, or software used). | Declarations (Conflicts of interest): none. |
|  | 14c | Declare any institutional approval needed or granted in the investigation. | Declarations (Ethics approval). |
|  | 14d | Include a statement on data availability, code availability (including the version of the statistical software used), and protocol registration. | Declarations (Data and code availability: public repository; no protocol registered); Methods, Statistical Analyses (software and versions). |

**The READUS-PV checklist for abstracts**

| **Section and topic** | **Item #** | **Checklist item** | **Location where item is reported** |
| --- | --- | --- | --- |
| Background | 1a | State the aim/rationale for performing the study. | Abstract, Background. |
|  | 1b | Specify the adverse event(s) and/or the drug(s) under study, when applicable. | Abstract, Background. |
|  | 1c | Specify the specific population or setting, when applicable. | Abstract, Methods (all reports with a fatal outcome in FAERS) and Results (age distribution). |
| Methods | 2a | Identify the study as a “disproportionality analysis” and specify the type of data used. | N/A: descriptive analysis. Data: Abstract, Methods (FAERS). |
|  | 2b | Specify the name of the database(s) used and the type of access. | Abstract, Methods (FAERS publicly available quarterly files). |
|  | 2c | Specify the timeframe and geographical region, when applicable. | Abstract, Methods (Q1 2015 through Q1 2026; US and non-US reports). |
|  | 2d | Specify the disproportionality measure(s) used and their statistical significance threshold(s). | N/A: no disproportionality measure. |
|  | 2e | Specify if a case-by-case analysis is performed. | Abstract, Methods (rule-based case-level assessment of alternative explanations). |
| Results | 3 | Report main findings including their precision (e.g., 95% confidence intervals), together with a short summary of the case-by-case analysis. | Abstract, Results. Summary of the case-level assessment included; N/A: confidence intervals. |
| Conclusion | 4a | Clearly report key conclusions. | Abstract, Conclusions. |
|  | 4b | Acknowledge that the disproportionality analysis is a hypothesis generating or refinement approach. | Abstract, Conclusions (fatal reports as a starting point for case-level assessment, not a measure of drug-attributable mortality). |
|  | 4c | State the implications and clinical relevance of the findings. | Abstract, Conclusions. |

**Supplementary Table S2. ATC classes reported with a descriptive label**

| **ATC code** | **ATC name** | **Label used** | **Cases** | **Members (cases as suspect; other level-4 codes)** |
| --- | --- | --- | --- | --- |
| N01AH | Opioid anesthetics | Fentanyl (N01AH) | 43,469 | Fentanyl (43,469; other codes: N02AB) |
| A01AC | Corticosteroids for local oral treatment | Systemic corticosteroids (A01AC) | 39,812 | Dexamethasone (22,292; other codes: C05AA, D07AB, D07XB, D10AA, H02AB, R01AD, S01BA, S01CB, S02BA, S03BA); Prednisolone (13,343; other codes: A07EA, C05AA, D07AA, D07XA, H02AB, R01AD, S01BA, S01CB, S02BA, S03BA); Hydrocortisone (6,045; other codes: A07EA, C05AA, D07AA, D07AB, D07AC, D07XA, H02AB, S01BA, S01CB, S02BA); Triamcinolone Acetonide (2,230; other codes: C05AA, D07AB, D07XB, H02AB, R01AD, R03BA, S01BA) |
| A01AD | Other agents for local oral treatment | Aspirin (A01AD) | 33,272 | Aspirin / Oxycodone (20,381; other codes: B01AC, N02AA, N02BA); Aspirin (12,891; other codes: B01AC, N02AJ, N02BA) |
| R05DA | Opium alkaloids and derivatives | Hydrocodone and codeine (R05DA) | 29,549 | Hydrocodone (23,953; other codes: N02AJ); Codeine (5,792; other codes: N02AJ) |
| D11AH | Agents for dermatitis, excluding corticosteroids | Tacrolimus and ruxolitinib (D11AH) | 26,598 | Tacrolimus (15,859; other codes: L04AD); Ruxolitinib (11,099; other codes: L01EJ) |
| A07EA | Corticosteroids acting locally | Prednisone and budesonide/formoterol (A07EA) | 26,319 | Prednisone (23,236; other codes: H02AB); Budesonide / Formoterol (3,151; other codes: D07AC, R01AD, R03AC, R03AK, R03BA, R03CC) |
| D08AX | Other antiseptics and disinfectants | Ethanol and isopropyl alcohol (D08AX) | 18,051 | Alcohol (15,792; other codes: V03AB, V03AZ); Isopropyl Alcohol (2,262; other codes: none) |
| C08CA | Dihydropyridine derivatives | Amlodipine and celecoxib (C08CA) | 15,567 | Amlodipine (10,587; other codes: C09BB, C09DB, C09DX, C09XA, C10BX); Celecoxib (5,027; other codes: L01XX, M01AH, N02AJ) |
| D07AA | Corticosteroids, weak (group I) | Methylprednisolone (D07AA) | 13,464 | Methylprednisolone (13,464; other codes: D07AC, D10AA, H02AB) |
| L01XK | Poly (ADP-ribose) polymerase (PARP) inhibitors | Olaparib and abiraterone (L01XK) | 12,893 | Abiraterone (7,146; other codes: L02BX); Olaparib (5,783; other codes: none) |
| A08AA | Centrally acting antiobesity products | Bupropion and topiramate (A08AA) | 11,885 | Bupropion (8,490; other codes: N06AX); Topiramate (3,622; other codes: N03AX) |
| A01AB | Antiinfectives and antiseptics for local oral treatment | Metronidazole, amphotericin B and chlorhexidine (A01AB) | 10,614 | Amphotericin B (4,861; other codes: A07AA, G01AA, J02AA); Chlorhexidine Gluconate (2,912; other codes: B05CA, D08AC, D09AA, R02AA, S01AX, S02AA, S03AA); Metronidazole (2,366; other codes: A02BD, D06BX, G01AF, J01RA, J01XD, P01AB); Chlorhexidine Gluconate / Isopropyl Alcohol (1,962; other codes: B05CA, D08AC, D08AX, D09AA, R02AA, S01AX, S02AA, S03AA) |
| A07AA | Antibiotics | Vancomycin and rifaximin (A07AA) | 10,549 | Vancomycin (5,356; other codes: J01XA, S01AA); Rifaximin (5,230; other codes: D06AX) |
| D04AA | Antihistamines for topical use | Diphenhydramine (D04AA) | 9,700 | Diphenhydramine (9,700; other codes: M01AE, R06AA) |
| N01BC | Esters of benzoic acid | Cocaine (N01BC) | 7,731 | Cocaine (7,731; other codes: R02AD, S01HA, S02DA) |
| D11AX | Other dermatologicals | Diclofenac (D11AX) | 7,690 | Diclofenac (7,297; other codes: M01AB, M02AA, S01BC); Diclofenac Potassium (3,326; other codes: M01AB, M02AA, S01BC); Diclofenac Diethylamine (2,043; other codes: M01AB, M02AA, S01BC) |
| C01EB | Other cardiac preparations | Ibuprofen (C01EB) | 6,894 | Ibuprofen (6,894; other codes: G02CC, M01AE, M02AA, N02AJ, R02AX) |
| G02CC | Antiinflammatory products for vaginal administration | Naproxen (G02CC) | 6,086 | Naproxen (6,086; other codes: M01AE, M02AA, N02CC) |
| A10BH | Dipeptidyl peptidase 4 (DPP-4) inhibitors | Sitagliptin and simvastatin (A10BH) | 4,780 | Simvastatin (2,677; other codes: C10AA, C10BA); Sitagliptin (2,123; other codes: A10BD) |
| C05AE | Muscle relaxants | Diltiazem (C05AE) | 4,649 | Diltiazem (4,649; other codes: C08DB) |
| S01AD | Antivirals | Trifluridine/tipiracil (S01AD) | 4,196 | Tipiracil / Trifluridine (4,196; other codes: none) |
| C01BA | Antiarrhythmics, class Ia | Dextromethorphan/quinidine (C01BA) | 3,092 | Dextromethorphan / Quinidine (3,092; other codes: R05DA) |
| D01AC | Imidazole and triazole derivatives | Fluconazole (D01AC) | 2,567 | Fluconazole (2,567; other codes: J02AC) |
| D06AX | Other antibiotics for topical use | Amikacin (D06AX) | 2,172 | Amikacin (2,172; other codes: J01GB, S01AA) |
| D06BB | Antivirals | Aciclovir (D06BB) | 2,074 | Acyclovir (2,074; other codes: J05AB, S01AD) |

*Ingredients with several ATC level-4 codes in RxClass were assigned to the first code in alphabetical order (classes of combination products excluded for single ingredients). For the 25 codes listed, this placed drugs in a class named after a local route, a combination product, or another use, so the class is reported with a descriptive label; class membership and all counts are unchanged. Classes are identified by code, so the two codes named ‘Antivirals’ (S01AD and D06BB) are reported separately. Cases: distinct cases with a suspected (PS or SS) drug of the class.*

**Supplementary Table S3. MedDRA preferred terms defining the exposure circumstances**

| **Priority** | **Category** | **MedDRA preferred terms** |
| --- | --- | --- |
| 1 | Suicide or self-harm | Completed Suicide; Intentional Overdose; Intentional Self-Injury; Poisoning Deliberate; Self-Injurious Behaviour; Suicide Attempt |
| 2 | Medication error | Accidental Overdose; Inappropriate Schedule of Product Administration; Incorrect Dose Administered; Medication Error; Product Administration Error; Wrong Drug Administered; Wrong Technique in Product Usage Process |
| 3 | Accidental exposure | Accidental Drug Intake by Child; Accidental Exposure to Product; Accidental Exposure to Product by Child; Accidental Poisoning |
| 4 | Abuse or misuse | Drug Abuse; Drug Dependence; Drug Diversion; Intentional Product Misuse; Substance Abuse |
| 5 | Off-label use | Intentional Product Use Issue; Off Label Use; Off-Label Use; Product Use in Unapproved Indication |
| 6 | Unspecified overdose | Drug Toxicity; Multiple Drug Overdose; Overdose; Toxicity to Various Agents |
| 7 | No exposure-circumstance term | None of the above (normal use or circumstances not reported) |

*A case is assigned to the first category (lowest priority number) for which it reports at least one PT. ‘Toxicity to various agents’ is classified as unspecified overdose, ‘Intentional product use issue’ as off-label use, and ‘Suicidal ideation’ is not used to define suicide or self-harm.*

**Supplementary Table S4. Rules used to identify alternative explanations for death**

| **Category** | **Rule** | **Field** | **Event families** |
| --- | --- | --- | --- |
| Helper | Uninformative indication | Indication | All |
| Helper | Non-clinical / mode-of-death PT | PT | All |
| 1. Underlying disease / indication | Malignancy | PT or indication | Arrest, Malignancy progression, GI haemorrhage, Infection, MODS, Dyspnoea, Symptoms |
| 1. Underlying disease / indication | Haematological malignancy | PT or indication | sub-classification of U01 |
| 1. Underlying disease / indication | Transplant / HIV | PT or indication | Infection, MODS, Symptoms |
| 1. Underlying disease / indication | HLH | PT or indication | Infection, MODS |
| 1. Underlying disease / indication | Pulmonary (arterial) hypertension | PT or indication | Dyspnoea, Symptoms |
| 1. Underlying disease / indication | IPF / interstitial lung disease | Indication | Infection, MODS, Dyspnoea, Symptoms |
| 1. Underlying disease / indication | IPF / interstitial lung disease | PT | Infection, MODS, Dyspnoea, Symptoms |
| 1. Underlying disease / indication | COPD | PT or indication | Arrest, Infection, MODS, Dyspnoea, Symptoms |
| 1. Underlying disease / indication | Liver cirrhosis / varices | PT or indication | Arrest, GI haemorrhage, Infection, MODS, Symptoms |
| 1. Underlying disease / indication | End-stage renal disease | PT or indication | Arrest, GI haemorrhage, Infection, MODS, Symptoms |
| 1. Underlying disease / indication | Peptic ulcer disease | Indication | GI haemorrhage |
| 1. Underlying disease / indication | Heart failure (indication) | Indication | Arrest, Dyspnoea |
| 1. Underlying disease / indication | Psychiatric disorder (indication) | Indication | Suicide |
| 1. Underlying disease / indication | Drug given for the event / critical illness | Indication of a class drug | Infection |
| 1. Underlying disease / indication | Drug given for the event / critical illness | Indication of a class drug | MODS |
| 1. Underlying disease / indication | Drug given for the event / critical illness | Indication of a class drug | Dyspnoea |
| 2. Suicide, overdose, poisoning | Toxicity to various agents / overdose | PT | All |
| 2. Suicide, overdose, poisoning | Suicide / suicide attempt | PT | All |
| 2. Suicide, overdose, poisoning | Drug taken as the means (indication) | Indication | All |
| 3. Alcohol, illicit drug, toxin | Alcohol | Drug (any role) | All |
| 3. Alcohol, illicit drug, toxin | Illicit drug | Drug (any role) | All |
| 3. Alcohol, illicit drug, toxin | Non-medicinal toxin | Drug (any role) | All |
| 3. Alcohol, illicit drug, toxin | Substance misuse/dependence | PT | All |
| 3. Alcohol, illicit drug, toxin | Substance misuse/dependence | Indication | All |
| 4. Competing fatal condition | Sepsis/serious infection | PT | Arrest, GI haemorrhage, Dyspnoea, Symptoms |
| 4. Competing fatal condition | Pneumonia | PT | Arrest, GI haemorrhage, Dyspnoea, Symptoms |
| 4. Competing fatal condition | COVID-19 | PT | Arrest, GI haemorrhage, Dyspnoea, Symptoms |
| 4. Competing fatal condition | Ischaemic heart disease | PT | Arrest, Infection, MODS, Dyspnoea, Symptoms |
| 4. Competing fatal condition | Heart failure/cardiomyopathy | PT | Arrest, GI haemorrhage, Infection, MODS, Symptoms |
| 4. Competing fatal condition | Stroke | PT | Arrest, GI haemorrhage, Infection, MODS, Dyspnoea, Symptoms |
| 4. Competing fatal condition | Pulmonary embolism | PT | Arrest, GI haemorrhage, Infection, MODS, Dyspnoea, Symptoms |
| 4. Competing fatal condition | Respiratory failure | PT | Symptoms |
| 4. Competing fatal condition | Major haemorrhage | PT | Arrest, Infection, MODS, Dyspnoea, Symptoms |
| 4. Competing fatal condition | Organ failure | PT | Dyspnoea, Symptoms |
| 4. Competing fatal condition | Injury/external cause | PT | Arrest, GI haemorrhage, Infection, MODS, Dyspnoea, Symptoms |
| 4. Competing fatal condition | Other acute fatal event | PT | Arrest, Infection, MODS, Dyspnoea, Symptoms |
| 5. Other drug with the same risk | Drug of another group with a recognised risk for the event (lexicons: CNS depressants, antithrombotics, immunosuppressants, others) | Drug (any role) | All except malignancy progression |
| 6. Highly complex report | ≥20 suspected ingredients, or ≥10 suspected ingredients and ≥20 PTs | Drug (PS/SS), PT | All |

*Rules are regular expressions matched on upper-case MedDRA terms or normalised ingredient names. Helper rules flag uninformative indications and non-clinical PTs. The regular expressions, drug lexicons, event families, unit tests, and the evidence for every case are given in Supplementary Data S1 (sheets Rules, Drug lexicons, Event families, Tests, Cases + evidence). GI, gastrointestinal; MODS, multiple organ dysfunction syndrome.*

**Supplementary Table S5. Adaptation of the rules to the case-level assessment of all 1,332,500 fatal reports**

| **Element** | **Rule at case level** | **Rationale** |
| --- | --- | --- |
| **Allocation** | Each death is allocated to one category: highly complex report > underlying disease > suicide, overdose or poisoning > alcohol, illicit drug or toxin > competing fatal condition > other drugs with the same risk > none documented. | Mutually exclusive categories that sum to 100% of the deaths; the same order as in the icon arrays. |
| **Highly complex report** | ≥20 distinct suspected products, or ≥10 suspected products and ≥20 PTs (as in the combination analysis). | Attribution to one drug is not attempted; the clinical rules are not applied (sensitivity analysis: rule switched off). |
| **Underlying disease** | Rules U01–U12 on all PTs and informative indications (U02 subdivides malignancies); U13 (psychiatric indication) only when a PT of completed suicide, suicide attempt, suspected suicide, suicidal behaviour, intentional self-injury, self-injurious behaviour or intentional overdose is reported. U14–U16 (drug given for the event) not applied. | Without an index event and class, psychiatric disorders explain suicide or self-harm only, and "drug of the class given for the event" is undefined. |
| **Suicide, overdose or poisoning** | Rules S01–S03; completed suicide counts as an explanation. | At case level there is no index event to exclude. |
| **Alcohol, illicit drug or toxin** | Rules A01–A05 (drugs in any role, PTs and indications). | As in the combination analysis. |
| **Competing condition: infection** | Sepsis or serious infection (C01) and pneumonia (C02) counted only if no reported drug (any role) belongs to the immunosuppressive lexicon (systemic corticosteroids, immunosuppressants and biologics, chemotherapy). | Infection is a recognized effect of these drugs. |
| **Competing condition: COVID-19** | COVID-19 (C03) always counted. | External infectious disease. |
| **Competing condition: cardiovascular** | Ischaemic heart disease (C04), heart failure (C05), ischaemic stroke (C06 without haemorrhagic terms) and pulmonary embolism (C07) counted only if no reported drug (any role) is in the cardiovascular-risk list below. | These events are recognized effects of the listed drugs. |
| **Competing condition: haemorrhage** | Major haemorrhage (C09), haemorrhagic stroke (C06 haemorrhagic terms) and subdural haematoma counted only if no reported drug (any role) belongs to the bleeding lexicon (antiplatelet agents, anticoagulants, NSAIDs, systemic corticosteroids, SSRIs/SNRIs, thrombolytics). | Bleeding is a recognized effect of these drugs. |
| **Competing condition: injury** | Injury or external cause (C11 without subdural haematoma) always counted. | External cause of death. |
| **Not used at case level** | Respiratory failure (C08), organ failure (C10) and other acute events (C12: anaphylaxis, gastrointestinal perforation, acute pancreatitis, diabetic ketoacidosis, status epilepticus, intestinal ischaemia). | Modes of death or events that are frequently drug-induced. |
| **Other drugs with the same risk** | Event families from the PTs: suicide or self-harm, cardiac, cardio-respiratory or respiratory arrest and respiratory depression → CNS lexicon; any haemorrhage, haematoma, melaena, haematemesis, haematochezia, haemoptysis or haemothorax → bleeding lexicon; sepsis, infection, pneumonia, bacteraemia, other serious infections, COVID-19 or multiple organ dysfunction → immunosuppressive lexicon. Counted when the drugs reported in any role belong to ≥2 different pharmacological groups of the lexicon, at least one of them suspected. | Co-attribution, not an alternative to a drug; groups are those of Supplementary Table S4 and Data S1 (sheet Drug lexicons). |
| **None documented: subgroups** | No clinical event: all PTs match the helper rule for non-clinical or mode-of-death PTs (e.g. Death, Sudden death, Cardiac arrest, Drug ineffective, product and administration terms). Event recognized for a reported drug: a competing condition not counted because a reported drug carries the same risk. Other clinical event: all remaining deaths. | Describes the deaths without a documented explanation. |
| **Minimal information (sensitivity)** | No clinical PT and no informative indication. | Excluded from the denominator in a sensitivity analysis. |
| **Cardiovascular-risk list** | NSAIDs (ibuprofen, naproxen, diclofenac, meloxicam, celecoxib, etoricoxib, rofecoxib, ketorolac, indometacin, piroxicam, nabumetone, etodolac, ketoprofen); JAK inhibitors (tofacitinib, baricitinib, upadacitinib, filgotinib, ruxolitinib); lenalidomide, thalidomide, pomalidomide; oestrogens, progestins and SERMs (estradiol and esters, conjugated estrogens, estriol, drospirenone, levonorgestrel, norethisterone, norgestimate, desogestrel, etonogestrel, medroxyprogesterone, raloxifene, bazedoxifene, tamoxifen); testosterone; epoetin, darbepoetin; tranexamic acid; VEGF/VEGFR and BCR-ABL inhibitors (bevacizumab, ramucirumab, aflibercept, ponatinib, nilotinib, sunitinib, sorafenib, lenvatinib, pazopanib, axitinib, cabozantinib, regorafenib, vandetanib, dasatinib, imatinib); anthracyclines and mitoxantrone; trastuzumab, pertuzumab; fluorouracil, capecitabine; carfilzomib; pioglitazone, rosiglitazone; dronedarone; cilostazol; itraconazole; fluoroquinolones (ciprofloxacin, levofloxacin, moxifloxacin, ofloxacin); tocilizumab; sumatriptan, ergotamine; romosozumab; emicizumab, factor VIIa, prothrombin complex; clozapine, olanzapine, quetiapine, risperidone, haloperidol | Drugs with labelled or well-established cardiovascular or thrombotic risk (myocardial infarction, heart failure, stroke, venous thromboembolism, aortic aneurysm or dissection). |

*Rule identifiers refer to Supplementary Table S4. Lexicon groups are matched on normalized ingredient names of drugs in any role (PS, SS, C, I); components of fixed-dose combinations count separately. PT, MedDRA preferred term; NSAID, non-steroidal anti-inflammatory drug; SERM, selective oestrogen receptor modulator; SSRI/SNRI, selective serotonin or serotonin–noradrenaline reuptake inhibitor; VEGF(R), vascular endothelial growth factor (receptor).*

**Supplementary Table S6. Alternative explanations for death in all 1,332,500 fatal reports: sensitivity analyses (a) and distribution of the categories across the 30 most frequent ATC classes (b)**

**(a) Deaths with at least one explanation other than another drug**

| **Analysis** | **Deaths with an explanation, n** | **Denominator, n** | **%** |
| --- | --- | --- | --- |
| Main analysis | 796,709 | 1,332,500 | 59.8 |
| Competing conditions counted even when a reported drug carries the same risk | 844,672 | 1,332,500 | 63.4 |
| Stricter complexity thresholds (≥30, or ≥15 suspects and ≥30 PTs) | 797,928 | 1,332,500 | 59.9 |
| Complexity rule switched off | 801,249 | 1,332,500 | 60.1 |
| Reports with minimal information excluded from the denominator | 786,789 | 1,110,875 | 70.8 |
| Underlying disease counted only when reported as a PT (indications ignored) | 469,640 | 1,332,500 | 35.2 |
| Malignancy reported only as a reaction term not counted | 743,390 | 1,332,500 | 55.8 |

**(b) Allocated category by ATC class (% of the class’s fatal cases)**

| **ATC class** | **Cases** | **Disease** | **Suicide, overdose** | **Alcohol, illicit, toxin** | **Competing** | **Other drugs only** | **Highly complex** | **None** | **Cat. 1–4** |
| --- | --- | --- | --- | --- | --- | --- | --- | --- | --- |
| Natural opium alkaloids | 75,781 | 3.5 | 59.9 | 13.6 | 0.7 | 0.6 | 7.8 | 13.9 | 77.7 |
| Other immunosuppressants | 62,787 | 83.8 | 0.1 | 0.0 | 0.5 | 1.3 | 3.5 | 10.7 | 84.4 |
| Anilides | 62,402 | 2.5 | 61.8 | 9.2 | 1.1 | 0.9 | 8.4 | 16.1 | 74.6 |
| PD-1/PD-L1 inhibitors | 55,567 | 87.1 | 0.0 | 0.0 | 0.6 | 0.1 | 0.2 | 12.1 | 87.7 |
| Direct factor Xa inhibitors | 47,500 | 8.1 | 1.9 | 0.1 | 11.3 | 13.2 | 0.2 | 65.2 | 21.4 |
| Fentanyl (N01AH) | 43,469 | 3.1 | 52.5 | 25.6 | 0.4 | 0.5 | 0.5 | 17.5 | 81.6 |
| Systemic corticosteroids (A01AC) | 39,812 | 62.0 | 0.4 | 0.1 | 2.2 | 7.0 | 12.2 | 16.1 | 64.7 |
| Benzodiazepine derivatives | 39,344 | 4.2 | 59.0 | 16.1 | 2.0 | 2.6 | 2.9 | 13.3 | 81.3 |
| Tumor necrosis factor alpha (TNF-alpha) inhibitors | 36,440 | 14.8 | 0.8 | 0.1 | 8.2 | 2.3 | 15.8 | 57.8 | 23.9 |
| Pyrimidine analogues | 36,354 | 90.3 | 0.2 | 0.0 | 0.5 | 0.8 | 0.6 | 7.6 | 91.0 |
| Other opioids | 35,240 | 2.1 | 61.7 | 8.4 | 0.7 | 0.4 | 7.8 | 18.9 | 72.9 |
| Aspirin (A01AD) | 33,272 | 3.8 | 47.2 | 4.5 | 4.7 | 17.7 | 1.7 | 20.2 | 60.2 |
| Diazepines, oxazepines, thiazepines and oxepines | 33,080 | 8.5 | 33.2 | 3.5 | 5.6 | 1.9 | 5.2 | 42.1 | 50.8 |
| Antihypertensives for pulmonary arterial hypertension | 31,933 | 75.6 | 0.3 | 0.2 | 1.7 | 0.1 | 0.1 | 22.1 | 77.8 |
| CD20 (Clusters of Differentiation 20) inhibitors | 31,166 | 60.9 | 0.3 | 0.1 | 4.6 | 4.3 | 15.6 | 14.1 | 65.9 |
| Nitrogen mustard analogues | 31,113 | 87.4 | 0.2 | 0.0 | 1.2 | 3.4 | 1.1 | 6.6 | 88.8 |
| Hydrocodone and codeine (R05DA) | 29,549 | 0.6 | 68.3 | 9.9 | 0.3 | 0.3 | 3.2 | 17.4 | 79.1 |
| Other protein kinase inhibitors | 28,409 | 81.6 | 0.1 | 0.0 | 0.8 | 0.0 | 0.0 | 17.4 | 82.5 |
| H2-receptor antagonists | 27,205 | 92.6 | 0.7 | 0.0 | 0.1 | 0.0 | 5.2 | 1.3 | 93.4 |
| Tacrolimus and ruxolitinib (D11AH) | 26,598 | 69.7 | 0.4 | 0.0 | 2.3 | 6.4 | 0.6 | 20.5 | 72.4 |
| Prednisone and budesonide/formoterol (A07EA) | 26,319 | 52.0 | 1.6 | 0.1 | 2.5 | 7.9 | 18.1 | 17.8 | 56.2 |
| Oripavine derivatives | 26,213 | 0.5 | 62.1 | 10.1 | 0.3 | 0.1 | 6.7 | 20.2 | 73.0 |
| Platinum compounds | 25,866 | 92.6 | 0.1 | 0.0 | 0.4 | 0.5 | 0.8 | 5.6 | 93.1 |
| Folic acid analogues | 25,785 | 54.7 | 3.4 | 0.1 | 2.5 | 4.8 | 19.6 | 15.0 | 60.7 |
| Selective serotonin reuptake inhibitors | 25,354 | 6.8 | 60.9 | 9.4 | 1.8 | 3.6 | 3.2 | 14.4 | 78.9 |
| Other antineoplastic agents | 24,976 | 61.7 | 0.0 | 0.0 | 0.7 | 0.1 | 0.0 | 37.3 | 62.4 |
| Platelet aggregation inhibitors excl. heparin | 24,729 | 64.4 | 1.5 | 0.1 | 5.7 | 8.0 | 0.7 | 19.6 | 71.7 |
| BCR-ABL tyrosine kinase inhibitors | 21,961 | 85.2 | 0.0 | 0.0 | 0.4 | 0.1 | 1.3 | 12.8 | 85.6 |
| Other antipsychotics | 21,004 | 4.5 | 12.4 | 1.9 | 9.1 | 1.9 | 0.6 | 69.6 | 27.9 |
| Other antidepressants | 20,632 | 6.1 | 63.7 | 7.6 | 2.3 | 2.3 | 4.7 | 13.1 | 79.7 |

*Disease, underlying disease; Competing, competing fatal condition. Categories are mutually exclusive (hierarchy in Supplementary Table S5); a case is counted under every class of its suspected drugs. Cat. 1–4, at least one explanation other than another drug (underlying disease, suicide or overdose, alcohol or illicit drug or toxin, competing condition). Class names followed by an ATC code are descriptive labels (Supplementary Table S2).*

**Supplementary Table S7. The 30 most frequent ATC class–event combinations: fatal ICSRs with at least one alternative or contributing explanation, main analysis and sensitivity analyses (%)**

| **#** | **Combination** | **n** | **Main in-class drugs** | **Main** | **S1** | **S2** | **S3** | **S4** | **S5** | **Shared** |
| --- | --- | --- | --- | --- | --- | --- | --- | --- | --- | --- |
| 1 | Benzodiazepine derivatives → Completed suicide | 11,587 | Alprazolam, Clonazepam, Lorazepam | 97.3 | 49.8 | 97.1 | 97.3 | 97.3 | 99.8 | 70.3 |
| 2 | PD-1/PD-L1 inhibitors → Malignant neoplasm progression | 11,249 | Pembrolizumab, Nivolumab, Durvalumab | 100.0 | 100.0 | 100.0 | 100.0 | 100.0 | 100.0 | 11.1 |
| 3 | Anilides → Completed suicide | 9,262 | Acetaminophen, Acetaminophen / Hydrocodone | 91.8 | 52.4 | 91.8 | 91.8 | 91.8 | 99.9 | 52.7 |
| 4 | Selective serotonin reuptake inhibitors → Completed suicide | 9,249 | Citalopram, Fluoxetine, Sertraline | 96.8 | 58.9 | 96.3 | 96.8 | 96.8 | 98.9 | 59.5 |
| 5 | Other antidepressants → Completed suicide | 8,225 | Venlafaxine, Trazodone, Duloxetine | 95.8 | 55.8 | 95.1 | 95.8 | 95.8 | 99.5 | 62.2 |
| 6 | Natural opium alkaloids → Completed suicide | 6,570 | Oxycodone, Morphine, Acetaminophen / Oxycodone | 95.4 | 54.6 | 95.3 | 95.5 | 95.5 | 99.6 | 65.3 |
| 7 | Diazepines, oxazepines, thiazepines & oxepines → Completed suicide | 6,191 | Quetiapine, Olanzapine, Clozapine | 95.5 | 60.2 | 95.0 | 95.5 | 95.5 | 98.9 | 63.2 |
| 8 | Direct factor Xa inhibitors → Gastrointestinal haemorrhage | 5,104 | Rivaroxaban, Apixaban | 62.5 | 15.3 | 59.4 | 62.5 | 62.5 | 66.7 | 44.6 |
| 9 | Systemic corticosteroids (A01AC) → Pneumonia | 3,839 | Dexamethasone, Hydrocortisone, Prednisolone | 97.0 | 89.1 | 96.6 | 97.0 | 97.0 | 97.1 | 71.8 |
| 10 | Natural opium alkaloids → Pain | 3,801 | Oxycodone, Morphine, Acetaminophen / Oxycodone | 98.4 | 98.4 | 98.4 | 97.5 | 91.6 | 98.5 | 54.8 |
| 11 | Other protein kinase inhibitors → Malignant neoplasm progression | 3,714 | Lenvatinib, Cabozantinib S-Malate, Pazopanib | 100.0 | 100.0 | 100.0 | 100.0 | 100.0 | 100.0 | 32.5 |
| 12 | Other immunosuppressants → Pneumonia | 3,708 | Lenalidomide, Azathioprine, Pomalidomide | 98.0 | 93.8 | 97.4 | 98.0 | 98.0 | 98.5 | 54.2 |
| 13 | CD20 inhibitors → Pneumonia | 3,387 | Rituximab, Obinutuzumab | 96.0 | 84.1 | 93.1 | 96.0 | 96.0 | 96.2 | 60.2 |
| 14 | Antihypertensives for PAH → Dyspnoea | 3,232 | Macitentan, Ambrisentan, Bosentan | 95.9 | 95.9 | 95.9 | 95.9 | 95.9 | 96.8 | 33.6 |
| 15 | TNF-α inhibitors → Pneumonia | 3,087 | Adalimumab, Infliximab, Etanercept | 78.9 | 66.9 | 72.6 | 78.9 | 78.9 | 79.7 | 53.7 |
| 16 | Benzodiazepine derivatives → Cardio-respiratory arrest | 3,063 | Alprazolam, Clonazepam, Diazepam | 99.2 | 84.8 | 98.9 | 99.2 | 99.2 | 99.8 | 34.6 |
| 17 | Platelet aggregation inhibitors excl. heparin → Dyspnoea | 2,963 | Treprostinil, Selexipag, Epoprostenol | 96.9 | 96.9 | 96.9 | 96.9 | 96.9 | 97.2 | 38.2 |
| 18 | CD20 inhibitors → Infection | 2,951 | Rituximab, Obinutuzumab | 97.7 | 92.7 | 96.4 | 97.7 | 97.7 | 97.8 | 47.4 |
| 19 | Folic acid analogues → Pneumonia | 2,900 | Methotrexate, Pemetrexed | 97.4 | 85.9 | 96.5 | 97.5 | 97.5 | 97.5 | 72.0 |
| 20 | Systemic corticosteroids (A01AC) → Sepsis | 2,851 | Dexamethasone, Prednisolone, Hydrocortisone | 94.3 | 81.4 | 93.5 | 94.3 | 94.3 | 94.6 | 38.6 |
| 21 | TNF-α inhibitors → Fatigue | 2,831 | Adalimumab, Infliximab, Etanercept | 97.2 | 97.2 | 97.2 | 96.9 | 88.1 | 97.3 | 87.4 |
| 22 | Natural opium alkaloids → Vomiting | 2,785 | Oxycodone, Oxycodone Terephthalate, Morphine | 97.7 | 97.7 | 97.7 | 97.2 | 88.8 | 97.7 | 65.2 |
| 23 | CD20 inhibitors → Fatigue | 2,757 | Rituximab, Obinutuzumab | 96.7 | 96.7 | 96.7 | 96.5 | 88.4 | 96.8 | 77.6 |
| 24 | TNF-α inhibitors → Pain | 2,721 | Adalimumab, Infliximab, Golimumab | 95.0 | 95.0 | 95.0 | 93.3 | 85.1 | 95.1 | 80.3 |
| 25 | Aspirin (A01AD) → Gastrointestinal haemorrhage | 2,624 | Aspirin, Aspirin / Oxycodone | 99.1 | 15.9 | 97.7 | 99.1 | 99.1 | 99.2 | 86.4 |
| 26 | Nitrogen mustard analogues → Sepsis | 2,585 | Cyclophosphamide, Ifosfamide, Melphalan | 99.7 | 90.6 | 99.7 | 99.7 | 99.7 | 99.7 | 41.5 |
| 27 | TNF-α inhibitors → Malaise | 2,556 | Adalimumab, Infliximab, Etanercept | 93.3 | 93.3 | 93.3 | 93.0 | 85.9 | 93.8 | 71.2 |
| 28 | Systemic corticosteroids (A01AC) → Multiple organ dysfunction syndrome | 2,548 | Dexamethasone, Prednisolone, Hydrocortisone | 92.6 | 79.4 | 92.3 | 92.0 | 90.9 | 92.7 | 12.3 |
| 29 | Other protein kinase inhibitors → Diarrhoea | 2,533 | Nintedanib, Lenvatinib, Cabozantinib S-Malate | 96.9 | 96.9 | 96.9 | 96.9 | 96.9 | 97.4 | 5.8 |
| 30 | Natural opium alkaloids → Fatigue | 2,532 | Oxycodone, Oxycodone Terephthalate, Acetaminophen / Oxycodone | 98.3 | 98.3 | 98.3 | 98.0 | 90.4 | 98.3 | 88.8 |

*Main, all six categories; S1, without ‘other drug with the same risk’; S2, other drug restricted to co-suspected drugs; S3, stricter complexity thresholds (≥30 suspects, or ≥15 suspects and ≥30 PTs); S4, complexity rule off; S5, minimal-information reports excluded from the denominator. Shared, deaths also counted under another class among the 30 combinations. 84,980 distinct deaths; 32.3% appear in more than one combination.*
